# Short-term harm from early inactive versus active empirical antibiotic therapy in patients with community onset bloodstream infections

**DOI:** 10.64898/2026.12.21.26371152

**Authors:** Kieran Johnstone, Daniel J Wilson, A Sarah Walker, David W Eyre

**Affiliations:** Big Data Institute, Nuffield Department of Population Health, University of Oxford, Oxford; Oxford University Hospitals NHS Foundation Trust, Oxford; Oxford Lifelong Learning, University of Oxford, Oxford; Modernising Medical Microbiology Unit, Nuffield Department of Medicine, University of Oxford, Oxford; NIHR Biomedical Research Centre, Oxford; NIHR Health Protection Research Unit in Antimicrobial Resistance and Healthcare-associated Infection

## Abstract

**Background:** Bloodstream infections (BSIs) require prompt empirical antimicrobial treatment, with guidelines balancing the harms of inactive treatment against the consequences of broad-spectrum prescribing. However, harm from timely but inactive empirical treatment in community-onset BSI remains uncertain.

**Methods:** We used inverse probability of treatment weighting to estimate the marginal risk difference from timely (within 3h of arrival to hospital) inactive versus active empirical antibiotics on early outcomes in adults with community-onset BSI in Oxfordshire, UK (2016-2024), who underwent timely assessment for sepsis. We then estimated the effect of prioritising broader-spectrum empirical antibiotics for high-risk patients.

**Findings:** Of 4,365 eligible encounters, 3,345 received timely antibiotics (2,617 active, 728 inactive). Inactive treatment was associated with higher 72h mortality than active treatment, absolute risk difference (RD) 4.4% (95% confidence interval: 2.3%,7.7%), relative risk (RR) 1.82 (1.40,2.58). This effect attenuated but persisted at one year, RD 0.9% (0.1%,2.1%); RR 1.15 (1.02,1.35). There was no evidence of association with critical care admission or successful discharge. Escalating the 20% of patients with greatest estimated baseline mortality risk to meropenem (or ciprofloxacin if penicillin-allergic), with all others receiving amoxicillin (or co-trimoxazole), was estimated to achieve 79.5% (75.9%,81.3%) of the potential benefit of universal active treatment.

**Interpretation:** Timely but inactive empirical treatment was estimated to lead to one additional death per 23 (13-44) encounters receiving timely inactive treatment, despite subsequent antibiotic switching. Risk-stratified broad-spectrum prescribing could achieve most potential benefit, but prospective evaluation of risk stratification and treatment-effect heterogeneity are needed.

**Funding:** National Institute for Health and Care Research.

## Introduction

Bloodstream infections (BSIs) are associated with substantial morbidity and mortality.^1,2^ Prompt recognition and initiation of antimicrobial therapy are central to effective care.^3–6^ However, pathogen isolation and antimicrobial susceptibility testing (AST) take time, meaning patients may receive timely but inactive empirical antibiotic treatment despite best practice. Empirical antibiotic guidelines must therefore balance short-term harms from ineffective treatment against longer-term risks of indiscriminate broad-spectrum antibiotic use. Quantifying the harm associated with inactive empirical treatment is thus essential to informing evidence-based antibiotic prescribing policies.

Previous studies attempting to quantify mortality risk from inactive treatment in BSI have varied substantially in populations, pathogens, exposure definitions, follow-up period and analytical methods, often aggregating community and hospital-onset BSI *(appendix, p2).*^7–10^ Studies specifically in community-onset BSI^11–18^ have reported effects ranging from no difference^12,13,16^ to more than threefold increased mortality in select populations.^14^ Empirical treatment has commonly been defined by a 24h treatment window,^12–15^ neglecting the importance of timely treatment:^3–6^ this definition fails to account for early antibiotic switching, and risks introducing immortal time bias by excluding early deaths.^7^ Furthermore, active treatment is typically compared to the aggregated group of patients receiving inactive or no antibiotics at all.^11,12,14,15,17^ Amongst patients assessed promptly, these represent distinct clinical decisions, as delayed initiation of antibiotics may be due to diagnostic uncertainty, lower acuity or health-system constraints, whereas inactive treatment represents unintended failure of empirical coverage in cases judged to need timely treatment. Most studies assessed mortality at 28-30 days^11,12,14,15,17,18^ or during hospitalisation,^13,16^ with limited exploration of appropriate follow-up duration.

However, longer follow-up may capture outcomes increasingly influenced by factors other than initial empirical antibiotic treatment. Finally, most analyses used conventional logistic^11–13,16^ or Cox^14,18^ regression models, with causal approaches being rare.^15,17^

Here, we estimate the causal effect of *in vitro* inactive versus active empirical treatment given within the first 3h of arrival on mortality, critical care admission and successful discharge, all within 72h, in adults presenting to hospital with community-onset BSI who were investigated for suspected sepsis. Additionally, we provide justification for the shorter follow-up duration, and explore the potential benefit of prioritising high-risk patients for broader-spectrum antibiotics.

## Methods

### Population

Analysis used the Infections in Oxfordshire Research Database (IORD): a data warehouse including inpatient admissions, outpatient appointments and emergency department (ED) attendances to four large hospitals forming the Oxford University Hospitals National Health Service Foundation Trust; vital signs taken during hospital attendances; medications prescribed by the hospital; microbiology (positive and negative results) and biochemistry/haematology results. The hospital group provides all acute services to the region comprising ∼900,000 individuals^19^ and all community and hospital laboratory and microbiological testing, with 24h laboratory and infection consult services. IORD has ethical approvals from the National Research Ethics Service South Central-Oxford C Research Ethics Committee (24/SC/0241), Health Research Authority and Confidentiality Advisory Group (19/CAG/0144) as a deidentified database without individual consent.

We included adult (≥16y) encounters with a bacterial pathogen isolated from blood cultures obtained within 48h of unscheduled arrival to hospital, including ED attendances, same day emergency care and emergency direct ward admissions between 1 May 2016 and 17 November 2024. After deduplicating and merging linked attendances into single illness episodes following prespecified rules, encounters were excluded where major logical inconsistencies suggested data mislinkage (e.g. arrival time record after discharge); blood cultures were negative, likely contaminant *(appendix, p26)* or fungal isolates, or were positive for the same pathogen within the preceding 14d; antibiotic susceptibility could not be determined; rare bacterial species were isolated (<10 isolates over study period); incomplete comprehensive medical assessment including NEWS2 score and blood tests recommended for assessing patients with suspected sepsis before the 3h landmark (time 0);^6^ or the event of interest (death/critical care admission/discharge) occurred within 3h (figure 1). Patients could contribute multiple encounters *(appendix, p3)*.

**Figure 1.**
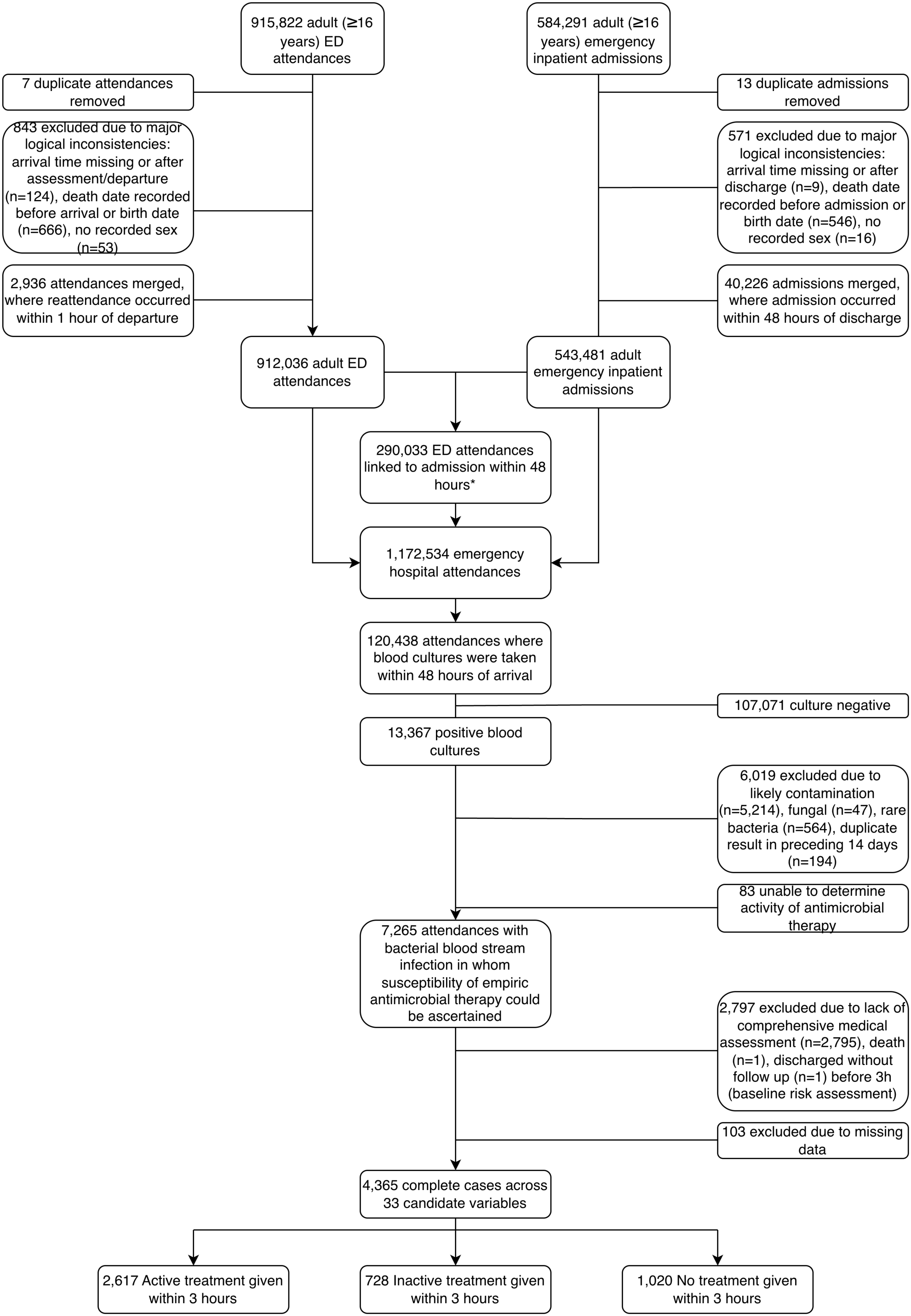
Identification of cases of community onset bloodstream infections from Infection in Oxfordshire Research Database. ED: Emergency Department. * As multiple attendances or admissions could occur within a single illness episode, the number of linked attendances does not reflect the number of rows removed during merging (appendix, p3).

### Primary Exposure

The primary exposure was whether active or inactive treatment was given within 3h of arrival to hospital. Active treatment was defined as administration of at least one antibiotic providing *in vitro* activity against the isolated pathogen (or all pathogens in polymicrobial infections), otherwise treatment was inactive. The target treatment window of three hours was informed by current National Institute for Health and Care Excellence (NICE) guidelines for antibiotic administration for patients with moderate risk of sepsis.^6^ Activity was derived from observed AST results; or, where not directly tested, inferred from other available susceptibility data and/or expert rules, including intrinsic resistance *(appendix, pp3-4)*. Patients who did not receive any antibiotics within 3h were categorised separately as no timely treatment.

### Outcomes

The primary estimand was the absolute mortality risk difference (RD) between active and inactive empirical treatment at 72h after hospital arrival, with follow-up commencing at the 3h landmark. 72h follow-up was informed by an exploratory, unadjusted comparison of mortality hazards over time between active and inactive treatment, using flexible parametric models, to focus on the effects most likely to be driven by inactive treatment itself *(appendix, p4).* Secondary outcomes were critical care admission and successful discharge (without readmission within 48h), both within 72h *(appendix, p4)*.

### Covariates

Covariates included demographic characteristics, health-system factors, vital signs, blood-gas parameters, laboratory tests and infection factors *(appendix, pp4-5).* For physiological observations, blood-gas parameters and laboratory tests, the earliest available measurement from 1h before to 3h after arrival was used, prioritising formal laboratory values over point-of-care test results where both measured the same parameter.

Pathogens were grouped as Enterobacterales, beta-haemolytic streptococci*, Pseudomonas aeruginosa, Enterococcus* spp*., Staphylococcus aureus,* other (monomicrobial) or polymicrobial (two pathogens from the same blood culture, or from different samples within the first 48h).

Suspected source of infection (abdominal, skin and soft tissue, respiratory, urinary, other specific, unclear) was determined from free-text antibiotic prescription indication, for antibiotics administered within the first 3h, using a pretrained bidirectional encoder representations from transformers (BERT) model.^20^ Where no treatment was given within 3h, infection source was classified as “unclear”.

The primary exposure, age, sex, ethnicity, Charlson score, Elixhauser score, any emergency admission in the last year, number of emergency admissions in the last year, presentation via ED, out of hours presentation (weekend or 2200-0700), suspected source of infection, and pathogen group were never missing. Analysis included complete cases for other covariates: deprivation (index of multiple deprivation decile), National Early Warning Score 2 (NEWS2) score, blood gas measurements (bicarbonate, chloride, glucose, lactate, pH), haemoglobin, mean corpuscular volume, platelets, white cell count, neutrophil-to-lymphocyte ratio, international normalised ratio (INR), creatinine, urea, potassium, sodium, albumin, alanine aminotransferase, bilirubin, calcium, and C-reactive protein (CRP). Continuous variables were assessed for pairwise collinearity, with no strongly collinear pairs observed; and were capped to limit the influence of extreme values *(appendix, pp4-5)*.

### Statistical Analysis

Follow-up ended at the event of interest, the prespecified outcome horizon, or the latest time known to be alive: last healthcare contact date (from subsequent hospital attendance and laboratory tests), or from national register data. For secondary outcomes, competing events (in-hospital mortality for both, and discharge for critical care admission) were accounted for using competing risks models.

Initial exploratory Cox proportional hazards models for mortality included complete cases across all 33 candidate variables with backward elimination (exit p=0.1), retaining timely treatment in all models. Non-linear relationships were modelled using natural cubic splines where this improved univariate model fit *(appendix, p5).* The final model was then refitted using complete cases for the selected covariates.

In our main analysis, inverse probability of treatment weighting (IPTW) was used to adjust for confounding using the union of covariates prognostic for mortality selected through backward elimination above and those identified as the minimal adjustment set from a pre-specified directed acyclic graph (DAG) *(appendix, pp5-6).* Amongst patients who received timely treatment, propensity scores were the probability of receiving inactive treatment calculated from a logistic regression model adjusting for these potential confounders. Primary analysis was restricted to the empirical region of common propensity-score support (i.e. patients with a reasonable predicted probability of receiving either active or inactive treatment).^21^ Weights were stabilised using the marginal probability of the treatment received, and capped at 1^st^ and 99^th^ percentiles to limit the influence of extreme weights.^21–24^ Covariate balance before and after weighting was assessed using standardised mean differences.

Marginal absolute risk difference (RD) and marginal relative risk (RR) for mortality at 72h was estimated from treatment-specific cumulative risks predicted using an IPTW-weighted Cox model under counterfactual active and inactive treatment scenarios *(appendix, p6).* Confidence intervals were derived from 10,000 bias-corrected and accelerated patient-level cluster-bootstrap, repeating the entire estimation procedure including propensity-score calculation. For secondary outcomes, estimates were derived from IPTW-weighted Fine-Gray subdistribution hazard models accounting for competing risks, using the same propensity score model as for mortality.

Where evidence of association was demonstrated, E-values were calculated to quantify the minimum strength of association between inactive treatment and the outcome required by an unmeasured confounder to produce a null estimate.

Sensitivity analyses included conventionally adjusted outcome models incorporating no timely treatment as a third exposure group, and IPTW using the same propensity score model, but allowing for outcome-specific covariate adjustment in the outcome regression model, for the overlap population *(appendix, p6).* For mortality, sensitivity analyses examined alternative follow-up durations (24h-1y), and inclusion of all treated patients without propensity score trimming. IPTW comparison of active versus aggregated inactive and no timely treatment was not possible, due to poor post-weighting covariate balance; and of active vs no timely treatment due to poor propensity score overlap *(appendix, p6).* Successful discharge was also evaluated at 7d, due to few discharges within 72h *(appendix, p7)*.

Finally, we estimated the impact of hypothetical alternative antibiotic guidelines on 72h mortality, determining activity as for the primary exposure. Mortality was predicted using a multivariable-adjusted model, assuming equivalent effects across active regimens *(appendix, p6).* Candidate empirical regimens were universal amoxicillin, co-trimoxazole, ciprofloxacin, amoxicillin with gentamicin, co-amoxiclav, piperacillin/tazobactam and meropenem. We also evaluated the proportion of total potential benefit (difference in mortality between universal active and inactive treatment) achieved by administering broad-spectrum treatment to those with the highest baseline mortality risk (predicted with inactive treatment) *(appendix, p6)*.

## Results

### Population

From 1^st^ May 2016 to 17^th^ November 2024, there were 1,172,534 emergency hospital attendances; blood cultures were obtained within 48h of arrival in 120,438 attendances, of which 13,367 attendances had positive cultures; 7,265 were judged to have clinically-significant bacterial BSI, of whom 4,470 received comprehensive assessment within 3h. One patient died and one was discharged without follow-up within 3h. 4,365 encounters had complete data across all 33 candidate variables, and were included in the analysis. 2,617 (60.0%) received active treatment, 728 (16.7%) received inactive treatment, and 1,020 (23.4%) received no treatment within 3h from arrival to hospital (Figure 1). 260/4,365 (6.0%) died, 259/4,316 (6.0%) were admitted to critical care (excluding 49 already admitted to critical care or discharged at 3h), and 930/4,335 (21.5%) were successfully discharged within 72h (excluding 30 successfully discharged within 3h).

Baseline demographics and biomarkers were similar between active and inactive treatment groups. However, *Enterococcus spp.*, *Pseudomonas aeruginosa* and polymicrobial infections were more likely to receive inactive treatment, and *Staphylococcus aureus* and beta-haemolytic streptococci less likely. Patients who received no timely treatment had lower NEWS2 scores, lactate and CRP, and less commonly presented to ED, and less commonly had Enterobacterales infections (Table 1).

**Table 1.** Baseline characteristics of the study population. Counts of categorical variables are reported with percentage of their cohort in parentheses; continuous variables are presented as median values with lower and upper quartiles in parenthesis. * as infection source was inferred from prescription data, it was not possible to determine the likely source of infection in these patients at time 0.

|  |  | All | Active at 3h | Inactive at 3h | None at 3h |
|---|---|---|---|---|---|
|  | Number of encounters, n (%) | 4365 (100%) | 2617 (60.0%) | 728 (16.7%) | 1020 (23.4%) |
| Demographics | Age | 77.8 (66.1-85.8) | 77.6 (65.6-85.3) | 79.5 (70.5-87.1) | 77.2 (64.0-85.6) |
|  | Male Sex | 2498 (57.2.%) | 1498 (57.2%) | 436 (59.9%) | 564 (55.3%) |
|  | White Ethnicity | 3527 (80.8%) | 2130 (81.4%) | 583 (80.1%) | 814 (79.8%) |
|  | Index of multiple deprivation decile | 8 (6-9) | 8 (6-9) | 8 (6-9) | 8 (6-9) |
| System factors | Emergency admission in last year | 2270 (52.0%) | 1311 (50.1%) | 454 (62.4%) | 505 (49.5%) |
|  | Acute admissions in last year§ | 2 (1-3) | 2 (1-3) | 2 (1-3) | 2 (1-3) |
|  | Out of hours attendance | 1920 (44.0%) | 1161 (44.4%) | 333 (45.7%) | 426 (41.8%) |
|  | Presented to ED | 3178 (72.8%) | 2015 (77.0%) | 578 (79.4%) | 585 (57.4%) |
| Clinical scores | NEWS2 | 5 (2-7) | 5 (3-8) | 5 (3-7) | 3 (1-4) |
|  | Charlson | 2 (1-4) | 2 (1-4) | 2 (1-4) | 2 (1-4) |
|  | Elixhauser | 8 (3-16) | 8 (3-15) | 9 (4-16) | 7 (2-15) |
| Blood gas parameters | Lactate (mmol/L) | 2.1 (1.4-3.3) | 2.3 (1.5-3.7) | 2.2 (1.4-3.5) | 1.7 (1.2-ì2.4) |
|  | pH | 7.42 (7.38-7.46) | 7.42 (7.38-7.46) | 7.42 (7.38-7.45) | 7.43 (7.39-7.46) |
|  | Bicarbonate (mmol/L) | 24.1 (21.9-25.9) | 23.8 (21.6-25.7) | 23.9 (21.5-25.9) | 24.7 (22.8-26.3) |
|  | Glucose (mmol/L) | 7.2 (6.0-9.2) | 7.2 (6.0-9.4) | 7.1 (5.9-8.9) | 7.1 (6.0-9.1) |
|  | Chloride (mmol/L) | 102 (98-106) | 102(99-106) | 103 (99-106) | 102 (98-105) |
| Biochemistry | Sodium (mmol/L) | 138 (135-140) | 138 (135-140) | 138 (135-140) | 138 (135-140) |
|  | Potassium (mmol/L) | 4.1 (3.8-4.4) | 4.1 (3.8-4.4) | 4.1 (3.8-4.5) | 4.1 (3.7-4.5) |
|  | Creatinine (µmol/L) | 82 (65-111) | 82 (64-110) | 83 (65-115) | 83 (65-111) |
|  | Urea (mmol/L) | 6.8 (4.7-10.3) | 6.7 (4.7-10.3) | 7.2 (5.1-11.2) | 6.6 (4.5-10.0) |
|  | C-reactive protein (mg/L) | 43 (9-130) | 44 (9-135) | 43 (10-132) | 38 (8-120) |
|  | Albumin (g/L) | 32 (26-36) | 31 (26-36) | 31 (25-35) | 32 (27-37) |
|  | Alanine aminotransferase (units/L) | 19 (13-32) | 19(13-31) | 18 (12-31) | 19 (13-33) |
|  | Bilirubin (µmol/L) | 10 (7-15) | 10 (7-15) | 10 (7-16) | 9 (7-14) |
| Haematology | White cell count (x10^9/L) | 8.5 (6.4-11.7) | 8.6 (6.4-11.9) | 8.5 (6.5-11.9) | 8.1 (6.3-11.2) |
|  | Haemoglobin (g/L) | 120 (105-134) | 119 (105-134) | 120 (105-134) | 120 (103-134) |
|  | Mean corpuscular volume (fL) | 91.9 (87.8-96.3) | 91.8 (87.7-96.2) | 92.2 (88.2-96.5) | 91.8 (87.8-96.2) |
|  | Platelets (x10^9/L) | 241 (180-316) | 242(179-317) | 235 (175-310) | 244 (188-320) |
|  | Neutrophil to Lymphocyte ratio | 4.6 (2.7-8.6) | 4.7 (2.6-8.9) | 4.8 (2.9-9.0) | 4.3 (2.6-7.6) |
|  | INR | 1.1 (1.0-1.2) | 1.1 (1.0-1.2) | 1.1 (1.0-1.2) | 1.1 (1.0-1.2) |
| Pathogen Group | Enterobacterales | 2365 (54.2%) | 1424 (54.4%) | 430 (59.1%) | 511 (50.1%) |
|  | *Staphylococcus Aureus* | 348 (8.0%) | 225 (8.6%) | 11 (1.5%) | 112 (11.0%) |
|  | Beta-haemolytic streptococci | 424 (9.7%) | 320 (12.2%) | 8 (1.1%) | 96 (9.4%) |
|  | *Enterococcus* spp. | 116 (2.7%) | 14 (0.5%) | 55 (7.6%) | 47 (4.6%) |
|  | *Pseudomonas aeruginosa* | 145 (3.3%) | 60 (2.3%) | 64 (8.8%) | 21 (2.1%) |
|  | Polymicrobial | 306 (7.0%) | 138 (5.3%) | 117 (16.1%) | 51 (5.0%) |
|  | Other | 661 (15.1%) | 436 (16.7%) | 43 (5.9%) | 182 (17.8%) |
| Infection Source | Unclear | 2872 (65.8%) | 1495 (57.1%) | 357 (49.0%) | 1020 (100%)* |
|  | Urinary | 560 (12.8%) | 426 (16.3%) | 134 (18.4%) | NA |
|  | Respiratory | 549 (12.6%) | 402 (15.4%) | 147 (20.2%) | NA |
|  | Abdominal | 214 (4.9%) | 156 (6.0%) | 58 (8.0%) | NA |
|  | Skin/Soft tissue | 103 (2.4%) | 84 (3.2%) | 19 (2.6%) | NA |
|  | Other specific | 67 (1.5%) | 54 (2.1%) | 13 (1.8%) | NA |
| Outcomes | Deaths (%) | 260/4365 (6.0%) | 159/2617 (6.1%) | 70/728 (9.6%) | 31/1020 (3.0%) |
|  | Critical Care Admission | 259/4316 (6.0%) | 201/2583 (7.8%) | 34/718 (4.7%) | 24/1015 (2.4%) |
|  | Successful Discharge | 930/4335 (21.5%) | 543/2597 (20.9%) | 126/719 (17.5%) | 261/1019 (25.6%) |

### Effect of timely inactive versus active treatment

Mortality was independently associated with age, deprivation decile, sex, international normalised ratio (INR), pathogen group, infection source, creatinine; with non-linear associations with NEWS2, lactate, chloride, glucose, pH, bicarbonate and number of emergency admissions in the last year *(appendix, p7).* The propensity score model included these factors plus Charlson comorbidity score and ethnicity, identified as components of the minimal adjustment set by the DAG.

Amongst timely (active or inactive) treated patients (n=3,345), no estimated propensity scores were 0 or 1. However, overlap between treatment groups was poor for scores <0.05 and >0.6 (figure 2a). Restricting analysis to the empirical region of common support (propensity score 0.05-0.6, n=2,702) achieved excellent covariate balance, with all standardised mean differences <0.05 after weighting (figure 2b), yielding an effective sample size of 2,496. Mean stabilised weight for encounters receiving active treatment was 1.00 (range: 0.81,1.91), versus 0.96 (0.42,2.42) with inactive treatment. The marginal absolute RD for 72h mortality was 4.4% (95% CI: 2.3%,7.7%), with 5.4% mortality if all received active treatment (4.3%,6.4%) versus 9.8% (7.8%,12.8%) if all received inactive treatment, corresponding to a number needed to harm (NNH) of 22.7 (13.0,43.5) and marginal relative risk (RR) 1.82 (1.40,2.58). RD for critical care admission by 72h was -1.7% (-3.7%,+0.6%), and for successful discharge -2.5% (-6.3%,+1.7%) (table 2).

**Figure 2.**
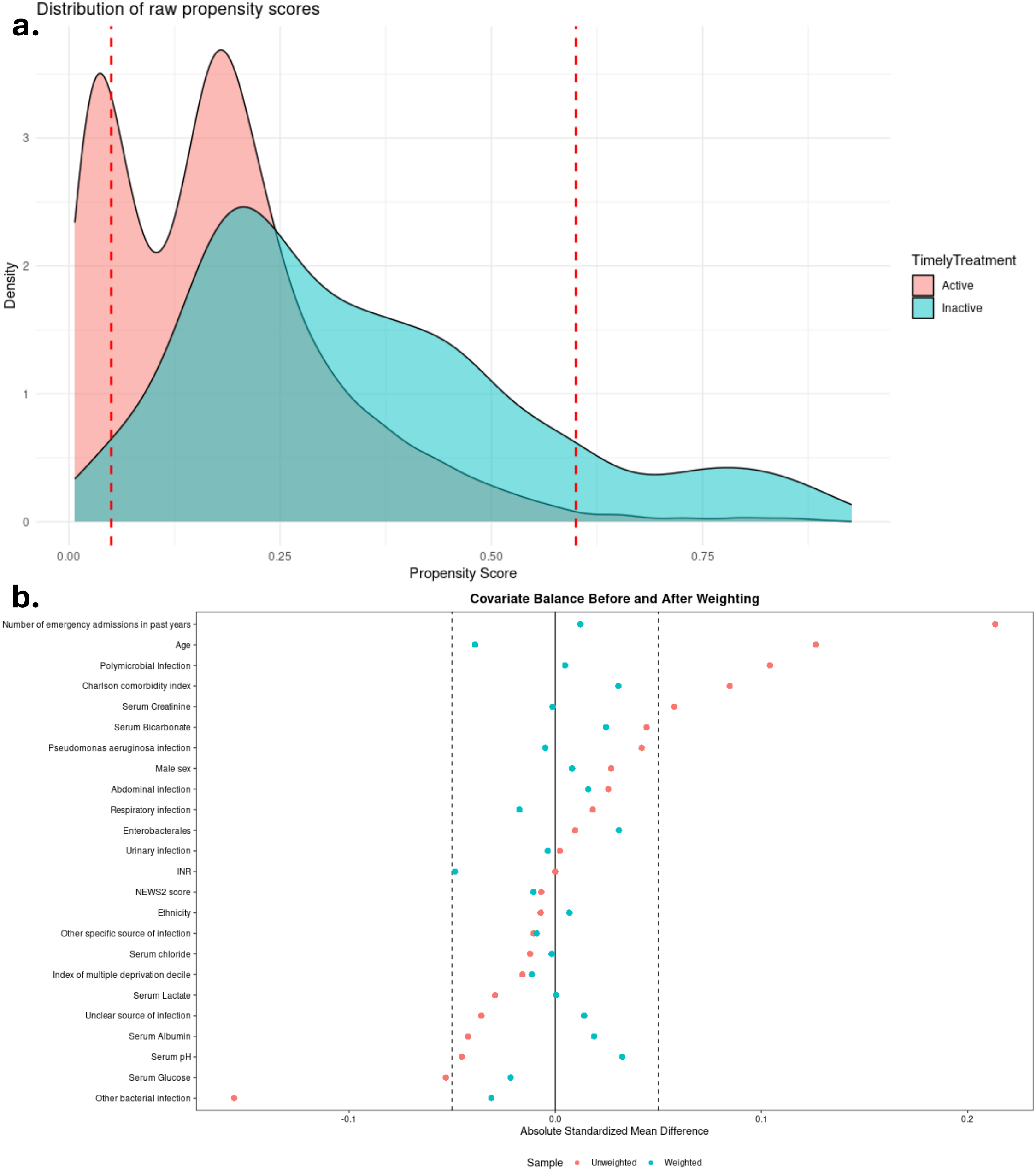
(a) raw propensity of (inactive) treatment for all encounters where active or inactive timely treatment was given. (b) Standardised mean differences in covariates between treatment groups with overlapping propensity scores before and after adjustment with inverse probability of treatment weighting.

**Table 2.**
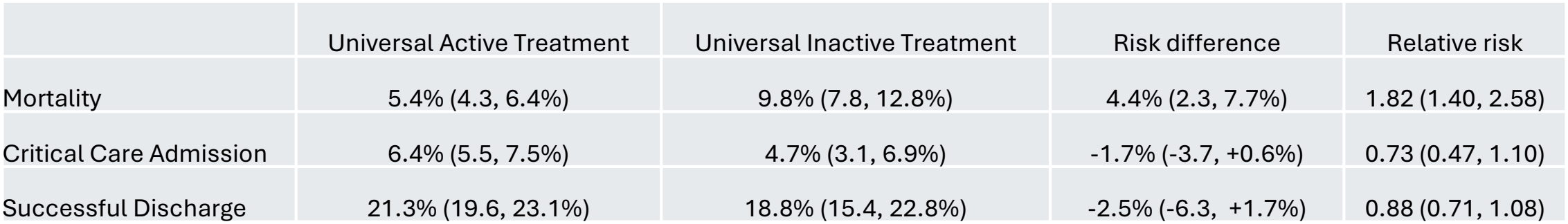
Estimated marginal outcomes at 72h under counterfactual active and inactive treatment scenarios in the propensity-score overlap population. Risks and risk differences are reported as percentages and absolute percentage points, respectively. All estimates are accompanied by 95% patient-level cluster-bootstrap confidence intervals.

|  | Universal Active Treatment | Universal Inactive Treatment | Risk difference | Relative risk |
|---|---|---|---|---|
| Mortality | 5.4% (4.3, 6.4%) | 9.8% (7.8, 12.8%) | 4.4% (2.3, 7.7%) | 1.82 (1.40, 2.58) |
| Critical Care Admission | 6.4% (5.5, 7.5%) | 4.7% (3.1, 6.9%) | -1.7% (-3.7, +0.6%) | 0.73 (0.47, 1.10) |
| Successful Discharge | 21.3% (19.6, 23.1%) | 18.8% (15.4, 22.8%) | -2.5% (-6.3, +1.7%) | 0.88 (0.71, 1.08) |

For mortality, the E-value calculated for the point estimate was 3.03, and 2.15 for the lower CI bound.

### Sensitivity Analyses

Conventional unweighted multivariable regression suggested inactive treatment was associated with higher 72h mortality versus active treatment, RD 3.0% (95% CI: 1.1,4.9%), with no evidence of association with no treatment versus active treatment, RD +0.6% (-1.4,+2.9%). For critical care admission, there was no evidence of difference between inactive versus active treatment, RD -1.0% (-2.9,+1.0%); no treatment was associated with lower incidence, RD -2.4% (-4.1,-0.3%). For successful discharge, there was no evidence of association with either inactive treatment, RD -2.4% (-5.7,+1.1%), or no treatment, RD 1.7% (-1.8%,+5.1%), *(appendix, p7)*.

Incorporating outcome-specific covariates into weighted outcome models produced similar estimates to IPTW alone (*appendix, p7)*.

Amongst all encounters receiving timely antibiotics, without propensity score capping, the marginal RD for 72h mortality was 2.8% (95% CI: 0.5,5.3%) for inactive versus active treatment. However, this estimate was sensitive to capping limits, suggesting that some of this attenuation may be due to instability introduced by extreme weights *(appendix, p13)*.

Risk difference attenuated with longer follow-up horizons. However, a difference was still observed at 1y, RD 0.9% (0.1,2.2%) *(appendix, p16).* Piecewise analysis provided no evidence of association between timely treatment exposure and mortality during later follow-up windows, indicating no evidence of catch-up mortality in the active treatment group (Figure 3).

**Figure 3.**
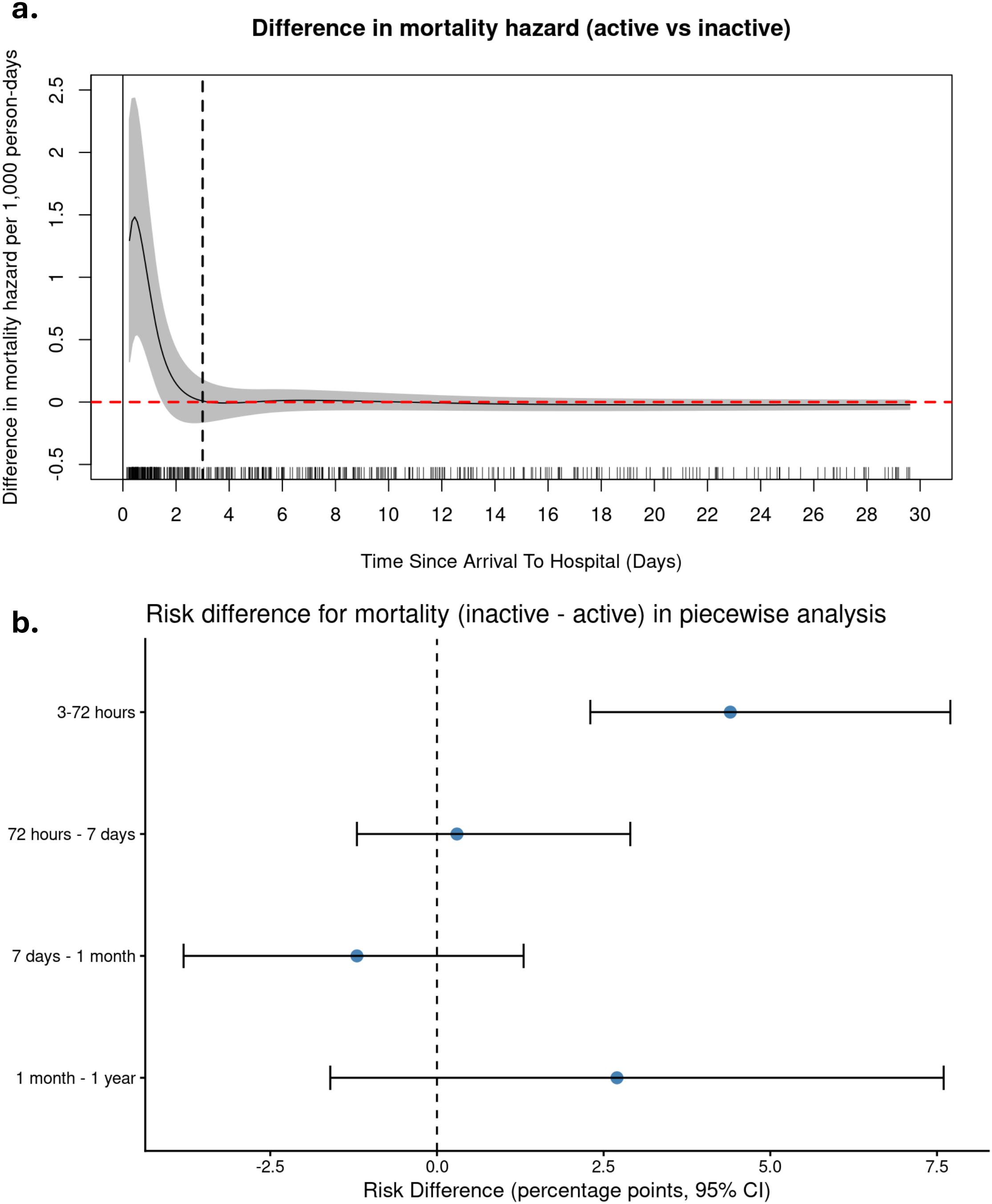
(a) Difference in hazard rates over time between patients receiving active and inactive timely treatment, estimated using a weighted flexible parametric model in the propensity-score overlap population. Time at risk starts at 3h from arrival to hospital. No risk difference and 72h are shown by red dashed black lines, respectively. (b) Risk difference for mortality between active and inactive treatment groups with overlapping propensity scores, conditional on survival to the start of each follow up period. In both panels, positive values indicate greater risk under inactive treatment.

At seven days, inactive treatment was associated with a lower cumulative incidence of successful discharge versus active treatment, RD -7.0% (95% CI: -11.9,-2.1%).

### Evaluation of universal treatment regimens

Hypothetically treating all patients with amoxicillin, predicted 7.9% 72h mortality (bootstrap 95% CI: 6.6-9.5%); versus 6.9% (5.8-8.0%) with co-amoxiclav; 6.8% (5.8-8.0%) with co-trimoxazole; 6.6% (5.5-7.6%) with ciprofloxacin; 5.9% (5.0-6.8%) with piperacillin/tazobactam; 5.7% (4.8-6.6%) with amoxicillin and gentamicin; and 5.4% (4.5-6.4%) with meropenem (Figure 4a).

**Figure 4.**
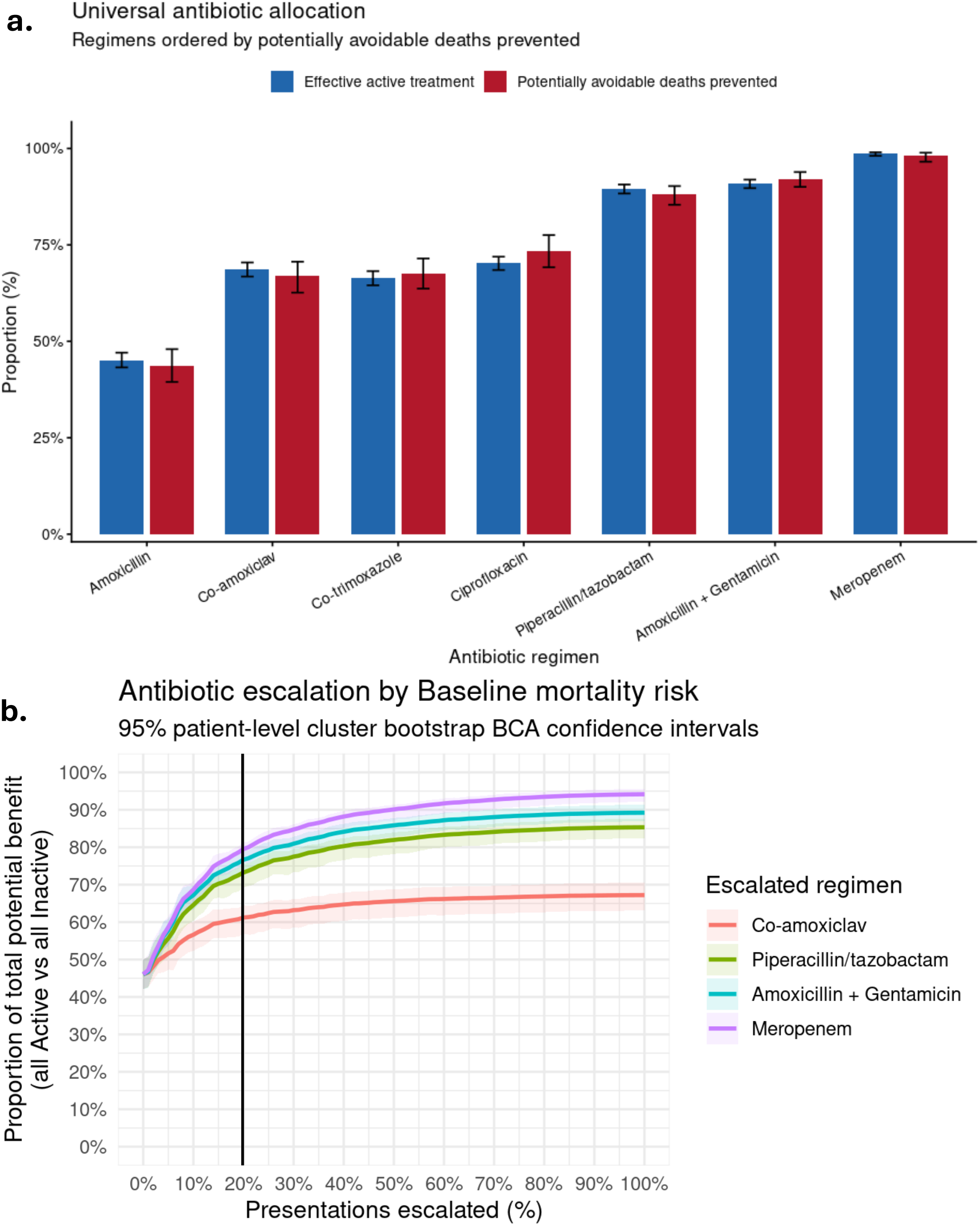
(a) Proportion of patients receiving active treatment (blue) under each treatment regimen shown alongside proportion of potential deaths avoided (red), derived from point estimates of mortality under each regimen versus maximum number of possible lives saved defined as the risk difference between all patients receiving active or inactive treatment, assuming universal adherence to the candidate antibiotic. (b) Proportion of potential deaths (differences between all active vs all inactive) avoided by allocating broader spectrum antibiotics to a fixed percentage of patients with highest baseline mortality risk, with all others receiving amoxicillin. Estimates in both panels are accompanied by 95% patient-level cluster-bootstrap confidence intervals.

Exploratory modelling estimated that administering broad-spectrum antibiotics (beta-lactam or ciprofloxacin if penicillin-allergic) to the 20% of patients predicted to be at greatest mortality risk with inactive treatment, and amoxicillin (co-trimoxazole if penicillin-allergic) to the remaining 80%, may avoid 61.2% (56.9-64.5%) of excess deaths expected with universal inactive treatment when escalating to co-amoxiclav; 73.3% (69.2-75.5%) with piperacillin/tazobactam; 76.7% (73.2-79.1%) with amoxicillin and gentamicin; and 79.5% (75.9-81.3%) with meropenem (Figure 4b).

## Discussion

Among adults presenting to hospital with community-onset BSI, who received timely antibiotics and comprehensive assessment for suspected sepsis, inactive empirical treatment was associated with an 82% relative increase in 72h mortality versus active treatment. This corresponded to one additional death for every 23 patients receiving inactive treatment, despite subsequent antibiotic switching. Whilst there was no evidence of association with successful discharge at 72h, 7% fewer successful discharges were estimated to occur by 7d with inactive treatment. The lack of evidence of association with critical care admission may reflect limited opportunity for empirical treatment to act biologically, given the median 10h to critical care admission *(appendix, p7)*.

As treatment activity is unknowable at initial contact, empirical antibiotic guidelines must balance this short-term risk against harms from indiscriminate broad-spectrum antibiotic use. Assuming homogenous relative treatment effect, escalating treatment in patients with greatest baseline mortality risk may yield much of the potential survival benefit, whilst limiting overall use of broad-spectrum antibiotics. However, these estimates are exploratory/hypothesis-generating, using idealised risk stratification incorporating several variables potentially unavailable at the point of care.

Whilst most previous studies have used longer follow-up, our findings suggest that excess mortality risk from receiving inactive empirical treatment is concentrated within the first few days of hospital attendance, which is consistent to subsequent switching to active therapy as blood culture results become available. This supports the use of shorter follow-up periods when investigating the immediate consequences of initial empirical treatment, as longer horizons may increasingly capture mortality from causes unrelated to the initial infection.

Additionally, unlike many previous studies, we separated no timely treatment from inactive timely treatment, to better isolate the effect of treatment activity. This distinguishes patients where a clinical need for early empirical treatment was identified from those where, despite timely comprehensive assessment, the clinical judgement was not to initiate antibiotics. Patients receiving no timely treatment had lower markers of acuity (NEWS2, lactate) and conventionally-adjusted analysis found no evidence of association between active or no timely treatment and mortality. This may reflect appropriate delay due to diagnostic ambiguity, lower acuity or other clinical or organisation factors. Furthermore, poor post-weighting covariate balance with aggregated inactive and no timely treatment groups prevented reliable IPTW estimation, supporting their distinction as different populations. Aggregating inactive and no treatment, alongside longer follow up windows, may explain much of the observed heterogeneity of effect estimates in previous studies.

Combining prognostic covariates identified through backward elimination and a pre-specified DAG resulted in an adjustment set greater than the minimal adjustment set from the DAG alone. This reduces dependence on the prespecified causal structure represented in the DAG, although potentially reduces statistical efficiency, and does not eliminate the possibility of residual confounding or adjustment bias. However, the calculated E-values indicate that substantial unmeasured confounding would be required to fully explain away the observed association between inactive treatment and 72h mortality.

Limitations of our study include potential misclassification of patients whose assessment and/or treatment was delayed beyond 3h due to non-clinical factors. However, this treatment window is supported by national guidelines.^6^ Additionally, risk of survivorship bias is low, as only two encounters were excluded due to events occurring within 3h, and it is improbable that antimicrobials would introduce a significant survival benefit within this window. Secondly, treatment effect was assumed to be equal between *in vitro* active antibiotics, ignoring differences in dose, pharmacodynamics and pharmacokinetics. Our analysis does not consider potential harms such as allergy, *Clostridium difficile* infection, and future AMR.

Data derive from a single UK region, with the primary analysis restricting to patients who received timely comprehensive medical assessment, and had overlapping propensity scores, which may limit generalisability. Whilst the relative harm from inactive treatment may be generalisable, empirical treatment guidelines, the prevalence of AMR, and therefore likelihood of receiving inactive treatment, will vary geographically. Causative pathogen was strongly associated with receiving inactive treatment. Thus, patients with *S. aureus*, beta-haemolytic streptococci and “other” pathogens were typically very unlikely to receive inactive treatment (propensity scores<0.05), whilst all Enterococcal infections were excluded from the primary analysis due to high likelihood (>0.6) of receiving inactive treatment *(appendix, pp12)*.

A further conceptual limitation is that as treatment activity cannot be known until AST results are available, empirical prescribing strategies informed by these findings would necessarily be applied primarily to patients who ultimately will have negative blood cultures, and in whom we cannot estimate the effect of inactive treatment, even where an infection is present. The at-risk population may therefore be significantly larger than the population studied here, due to high rates of negative cultures in patients presenting with sepsis syndromes, where a bacterial infection is likely present, and thus may be at risk of harm from inactive empirical antibiotic treatment.^25–27^ Previous work using IORD demonstrated that 51% of patients with negative blood cultures had indistinguishable longitudinal CRP trajectories from those with confirmed BSI.^27^

As an illustrative extrapolation based on available data, to be interpreted cautiously, if we assume that 51% of the 110,000 culture-negative encounters have a clinically significant bacterial infection (comparable to those with positive cultures), and that a similar proportion receive timely comprehensive assessment and treatment, we estimate around 2,400 total significant infections in Oxfordshire each year. From this, we estimate that around 550 patients are likely to receive inactive early empirical treatment each year, of whom 24 are expected to die.

Extrapolating nationally, with 56,000 confirmed cases of community-onset BSI in 2023/24,^28^ assuming the true at-risk population is between two and four times this number, and assuming similarly to Oxfordshire that active treatment is administered in 65-85% of cases, we speculate that approximately 740-3,500 excess deaths could be associated with inactive empirical treatment in England annually *(appendix, p24)*.

In adults with community-onset BSI receiving timely comprehensive assessment, inactive empirical treatment within 3h was associated with increased early mortality, with a smaller but persisting difference through one year. These harms should be considered when developing empirical antibiotic guidelines, and balanced against harms from broader-spectrum antibiotic use. Prioritising broader-spectrum empirical treatment to the highest risk patients could deliver most of the potential benefit without requiring universal escalation. Further work is needed to prospectively identify high-risk patients, formally evaluate treatment-effect heterogeneity, and directly compare candidate antibiotic regimens while accounting for differences beyond *in vitro* antimicrobial activity.

## Data Availability

The datasets analysed during the current study are not publicly available as they contain personal data but are available from the Infections in Oxfordshire Research Database (https://oxfordbrc.nihr.ac.uk/research-themes-overview/antimicrobial-resistance-and-modernising-microbiology/infections-in-oxfordshire-research-database-iord/), subject to an application and research proposal meeting the ethical and governance requirements of the Database. For further details on how to apply for access to the data and for a research proposal template please.

## Declarations

### Author contributions

KJ, DWE and ASW designed the study. KJ and DWE directly accessed and verified the underlying data. KJ carried out the data analysis. All authors contributed to drafting the manuscript and to its critical review and revision.

## Acknowledgements

This work uses data provided by patients and collected by the UK’s National Health Service as part of their care and support. We thank all the people of Oxfordshire who contribute to the Infections in Oxfordshire Research Database.

Research Database Team: L Butcher, H Boseley, C Crichton, DW Crook, J Davies, D Eyre, R Harrington, G Hayward, K Jeffery, F Kemp, E Morris, TEA Peto, D Prieto-Alhambra, R Shackell, B Shine, AS Walker, K Woods.

Patient and Public Panel: M Ahmed, G Blower, J Hopkins, R Mandunya, S Markham.

## Bibliography

1 Schechner V, Wulffhart L, Temkin E, et al. One-year mortality and years of potential life lost following bloodstream infection among adults: A nation-wide population based study. The Lancet Regional Health – Europe 2022; 23. DOI:10.1016/j.lanepe.2022.100511.

2 Kontula KSK, Skogberg K, Ollgren J, Järvinen A, Lyytikäinen O. Population-Based Study of Bloodstream Infection Incidence and Mortality Rates, Finland, 2004–2018. Emerg Infect Dis 2021; 27: 2560–9.

3 Prescott HC, Antonelli M, Alhazzani W, et al. Surviving Sepsis Campaign: international guidelines for management of sepsis and septic shock 2026. Intensive Care Med 2026; 52: 863–936.

4 Huang J, Yang J, Liu J. The association between mortality and door-to-antibiotic time: a systematic review and meta-analysis. Postgraduate Medical Journal 2023; 99: 1000–7.

5 Kumar A, Roberts D, Wood KE, et al. Duration of hypotension before initiation of effective antimicrobial therapy is the critical determinant of survival in human septic shock*. Critical Care Medicine 2026; 34: 1589–96.

6 National institute for health and care excellence. Overview | Suspected sepsis in people aged 16 or over: recognition, assessment and early management | Guidance | NICE. 2025; published online Nov 19. https://www.nice.org.uk/guidance/ng253 (accessed Dec 21, 2026).

7 Hassoun-Kheir N, Redin MR, Labi A-K, et al. Nomenclature, definitions, and methodological approaches to estimate the association between antimicrobial treatment and clinical outcomes of drug-resistant bloodstream infections. Clinical Microbiology and Infection 2025; 31: 1972– 9.

8 Hung Y-P, Lee C-C, Ko W-C. Effects of Inappropriate Administration of Empirical Antibiotics on Mortality in Adults With Bacteraemia: Systematic Review and Meta-Analysis. Front Med 2022; 9: 869822.

9 Paul M, Shani V, Muchtar E, Kariv G, Robenshtok E, Leibovici L. Systematic Review and Meta-Analysis of the Efficacy of Appropriate Empiric Antibiotic Therapy for Sepsis. Antimicrob Agents Chemother 2010; 54: 4851–63.

10 Zasowski EJ, Bassetti M, Blasi F, et al. A Systematic Review of the Effect of Delayed Appropriate Antibiotic Treatment on the Outcomes of Patients With Severe Bacterial Infections. Chest 2020; 158: 929–38.

11 Lee C-C, Lee C-H, Hong M-Y, Hsieh C-C, Tang H-J, Ko W-C. Propensity-matched analysis of the impact of extended-spectrum β-lactamase production on adults with community-onset Escherichia coli, Klebsiella species, and Proteus mirabilis bacteremia. Journal of Microbiology, Immunology and Infection 2018; 51: 519–26.

12 Lee C-H, Yang C-Y, Hsieh C-C, Hong M-Y, Lee C-C. Differential impacts of inappropriate empirical therapy on ED patients with Staphylococcus aureus and streptococci bacteremia. The American Journal of Emergency Medicine 2020; 38: 940–6.

13 Aryee A, Rockenschaub P, Gill MJ, Hayward A, Shallcross L. The relationship between clinical outcomes and empirical antibiotic therapy in patients with community-onset Gram-negative bloodstream infections: a cohort study from a large teaching hospital. Epidemiol Infect 2020; 148: e225.

14 Hsu Y-C, Hong M-Y, Tsai C-H, Su B-A, Lee C-C. Associations between delays in appropriate antimicrobial therapy or adequate source control and mortality adults with community-onset bacteremia: etiologic anaerobes vs. aerobes. Journal of Infection and Chemotherapy 2026; 32: 103031.

15 Huang P-H, Lee C-H, Chi C-H, Hong M-Y, Lee C-C. Dissimilar impacts of inappropriate administration of empirical antimicrobials on mortality between cirrhotic and non-cirrhotic adults with bloodstream infections. Journal of Infection and Chemotherapy 2026; 32: 102973.

16 Capsoni N, Azin GM, Scarnera M, et al. Bloodstream infections due to multi-drug resistant bacteria in the emergency department: prevalence, risk factors and outcomes—a retrospective observational study. Intern Emerg Med 2025; 20: 573–83.

17 Hung Y-P, Chen P-L, Ho C-Y, et al. Prognostic Effects of Inappropriate Empirical Antimicrobial Therapy in Adults With Community-Onset Bacteremia: Age Matters. Front Med 2022; 9: 861032.

18 Lee C-C, Lee C-H, Hong M-Y, Tang H-J, Ko W-C. Timing of appropriate empirical antimicrobial administration and outcome of adults with community-onset bacteremia. Crit Care 2017; 21: 119.

19 Office for Health Improvement and Disparities. NHS acute (hospital) trust catchment populations: April 2026. GOV.UK. 2026; published online May 11. https://www.gov.uk/government/statistics/nhs-acute-hospital-trust-catchment-populations-april-2026 (accessed Dec 21, 2026).

20 Yuan K, Yoon CH, Gu Q, et al. Transformers and large language models are efficient feature extractors for electronic health record studies. Commun Med 2025; 5: 83.

21 Crump RK, Hotz VJ, Imbens GW, Mitnik OA. Dealing with limited overlap in estimation of average treatment effects. Biometrika 2009; 96: 187–99.

22 Austin PC, Stuart EA. Moving towards best practice when using inverse probability of treatment weighting (IPTW) using the propensity score to estimate causal treatment effects in observational studies. Statistics in Medicine 2015; 34: 3661–79.

23 Cole SR, Hernan MA. Constructing Inverse Probability Weights for Marginal Structural Models. American Journal of Epidemiology 2008; 168: 656–64.

24 Lee BK, Lessler J, Stuart EA. Weight Trimming and Propensity Score Weighting. PLoS ONE 2011; 6: e18174.

25 Źródłowski T, Sobońska J, Salamon D, McFarlane IM, Ziętkiewicz M, Gosiewski T. Classical Microbiological Diagnostics of Bacteremia: Are the Negative Results Really Negative? What is the Laboratory Result Telling Us About the “Gold Standard”? Microorganisms 2020; 8: 346.

26 Samuel L. Direct-from-Blood Detection of Pathogens: a Review of Technology and Challenges. J Clin Microbiol 2023; 61: e00231–21.

27 Gu Q, Wei J, Yoon CH, et al. Distinct patterns of vital sign and inflammatory marker responses in adults with suspected bloodstream infection. Journal of Infection 2024; 88: 106156.

28 UK Health Secuirty Agency. Annual epidemiological commentary: Gram-negative, MRSA, MSSA bacteraemia and C. difficile infections, up to and including financial year 2024 to 2025. GOV.UK. 2026; published online Sept 12. https://www.gov.uk/government/statistics/mrsa-mssa-and-e-coli-bacteraemia-and-c-difficile-infection-annual-epidemiological-commentary/annual-epidemiological-commentary-gram-negative-mrsa-mssa-bacteraemia-and-c-difficile-infections-up-to-and-including-financial-year-2024-to-2025 (accessed Dec 21, 2026).

