## Appendix for "Short-term harm from early inactive versus active empirical antibiotic therapy in patients with community onset bloodstream infections"

**Contents**

1. Contents……………………………………………………………………………...….…. p. 1
2. Literature Review……………………………………………………………………….…. p. 2
3. Supplementary Methods……………………………………………………………..…. pp. 3-6
4. Supplementary Results.…………………………………………………………………..... p. 7
5. Supplementary Tables………………………………………………………………… pp. 8-16
6. Supplementary Figures………………………………………………..….………….. pp. 17-24
7. Supplementary Data………………………………………………………………..….pp. 25-29
8. Supplementary Bibliography………………………………………………….….….. pp. 30-33

**Literature Review**

A pragmatic literature review of primary original research studies indexed in PubMed from 1 Jan 2016 to 10 September 2026 was conducted, using search terms: ("bloodstream infection*"[tiab] OR bacteremia[tiab] OR bacteraemia[tiab]) AND (appropriate*[tiab] OR inappropriate*[tiab] OR concord*[tiab] OR discord*[tiab] OR activ*[tiab] OR inactiv*[tiab] OR effective*[tiab] OR ineffective*[tiab]) AND (antibiotic*[tiab] OR antimicrobial*[tiab]) AND (empiric*[tiab] OR initial[tiab]) AND (mortality[tiab] OR death*[tiab]). Each result was reviewed by a single author. Original research studies were excluded if only conducted in children, healthcare associated infections only, did not use in-vitro activity to define appropriate treatment; did not have a clear definition for empirical treatment; or where multivariable analysis was not performed.

From this, we identified 53 studies,^1–53^ of which 8 specifically estimated the effect of inactive treatment in community-onset bloodstream infections (BSI).^1–8^ Critique of these studies is given in the main text. Effect estimates for studies exclusively looking at community onset BSI are shown in supplementary table 1, with studies aggregating community and hospital-onset infections shown in supplementary table 2. Where studies where not explicit in their inclusion of hospital or community-onset infections, they were assumed to be combined.

**Supplementary Methods**

**Population**

All unscheduled hospital attendances were eligible, including presentations to the emergency department, same-day emergency care (SDEC), and direct emergency inpatient admissions. Emergency inpatient admissions (including ambulatory care) were included where the admission method code indicated emergency admission of a not already admitted patient (21, 22, 24, 2A or 2D).^54^ Where multiple records had identical arrival times for the same patient, records were reviewed and the entry most consistent with the recorded admission duration and completeness of clinical data was retained. Exclusion criteria for both ED attendances and inpatient admissions that were applied prior to linking ED and acute inpatient admissions were:

- Arrival time missing or after assessment/departure/discharge
- Date of birth recorded after arrival to hospital
- Date of death recorded before arrival or date of birth
- Sex not recorded or recorded as unknown

Figure 1 does not show exclusions due to birth recorded after arrival to hospital, as this was not observed in any cases.

Repeat ED attendances occurring within 1 hour of departure were merged and considered to be a single ED attendance. Similarly, emergency inpatient admissions (admission method code 21 – emergency admission from emergency care department of the same healthcare provider) within 48h of departure from ED or discharge from hospital, were merged and assumed to be a single illness episode. This included planned return to ambulatory care, failed discharge, and ongoing care through hospital at home services. If a patient had multiple ED attendances more than one hour apart within a 48-hour period in which positive blood cultures were obtained, the earliest of these attendances was considered as the index presentation.

Pathogens were excluded if deemed likely contaminants (supplementary data). Rare pathogens (isolated fewer than 10 times in the study period) were excluded, as these included several likely environmental contaminants and organisms associated with atypical host susceptibility, which were considered less representative of the target population with BSI (supplementary data). Each pathogen in a sample that isolated multiple pathogens was considered separately, such that if a pathogen was isolated alongside a suspected contaminant, this would be assessed as a monomicrobial infection.

Patients were excluded where comprehensive medical assessment was not undertaken prior to baseline risk assessment (3h after arrival), following national guidelines on assessment and management with suspected sepsis.^55^ This requires evidence of the following having been obtained by this point: complete NEWS2 score, point-of-care blood gas analysis, formal laboratory testing of biochemistry (urea and electrolytes, C-reactive protein, liver function tests) and haematology (full blood count).

Data were cleaned and processed in Python 3.11.10, using *polars*.

**Primary Exposure**

Where possible, susceptibility was determined directly from the in-vitro phenotypic susceptibility for each antibiotic, allowing for analogous drugs being used in the laboratory testing. Only isolates reported as susceptible at standard exposure were considered as active treatment; any result other than susceptible (e.g. susceptible, increased exposure) was considered to be inactive. Otherwise, susceptibility was inferred from the available susceptibilities and expert recommendation as follows:

1. Intrinsic resistance was inferred from the European Committee on Antimicrobial Susceptibility Testing (EUCAST) expert rules, using the *AMR* library for R. Sanford Guide^56^ “Not recommended” was taken to mean intrinsically resistant.
2. Where a pathogen was susceptible to a narrower spectrum antibiotic of the same class, it was assumed susceptible to broader spectrum antibiotics from the same class.
3. Where a pathogen was resistant to a broader spectrum antibiotic of the same class, it was assumed resistant to narrower spectrum antibiotics from the same class.
4. Where activity could not be determined through these means, individual pathogen-drug combinations were reviewed by an expert microbiologist for probable intrinsic resistance.
5. Where the activity of all administered antibiotics could not be determined, the encounter was excluded (main text, figure 1).

Specific inferences used in steps 2-4 are given in supplementary data.

For pathogens at risk of clinically significant inducible AmpC production, susceptible AST results for ceftriaxone, ceftazidime and piperacillin/tazobactam were overridden and classified as inactive treatment because of the risk of resistance emerging during therapy.

For polymicrobial infections, active treatment was defined only where active treatment was given against each pathogen within 3h.

**Outcomes**

Death was recorded only at date-level resolution in national register data. Where registered death date was within 1 day of discharge from hospital, and discharge method or destination codes indicated discharged as deceased, time of death was set as time of discharge. Otherwise, time of death was imputed as midday.

To inform the follow-up period of interest, an unadjusted flexible parametric survival model was fitted to all eligible encounters receiving either timely active or inactive treatment, with follow-up restricted to 30 days. The model was fitted using R *rstpm2*, which implements Royston-Parmar flexible parametric survival models.^57,58^ The baseline log cumulative hazard was modelled using a natural cubic spline with four degrees of freedom, and the treatment effect also allowed to vary over time using a natural cubic spline with two degrees of freedom. The fitted model was used to estimate the difference in mortality hazard rates between treatment groups over time (supplementary figure 1).

Time of critical care admission was recorded as the start time for a ward stay in a higher dependency location (intensive care or high dependency unit).

Successful discharge was defined as hospital discharge within 72h of arrival without a further admission within 48h, using the episode-linkage rules described above.

**Covariates**

Composite measures e.g. National Early Warning Score (NEWS2) were used in preference to constituent parameters. When a variable was measured both on point of care blood gas and formal laboratory testing, the laboratory value was used. Although formal laboratory test results may not be available within 3h, laboratory parameter values were included where the sample was obtained within 3h. Samples taken after this were not included, as obtaining laboratory tests were part of comprehensive medical assessment (see exclusion criteria), and timing of sampling is likely informative.^59^ Furthermore, inclusion of variables measured after baseline risk assessment could introduce bias through adjustment of variables influenced by treatment or subsequent clinical events.

Pathogen group was included, despite not being knowable at the time of initial assessment, as the causative pathogen was considered likely to influence both empirical antibiotic activity and mortality risk. We assumed that organisms isolated from blood cultures obtained within 48h of arrival were responsible for infection present at initial assessment.

Comorbidity and acuity scores were calculated using ICD-10 codes from any episode (of any spell) that ended within 1 year before the index admission, plus secondary ICD-10 codes from the current admission, using the *comorbidity* library for R.^60^ Comorbidity scores were set to zero where no admissions were recorded in the preceding year and no secondary diagnoses were recorded for the current admission. Binary flags for emergency admission in the previous year was included, with the positive class set as reference, alongside number of admissions/attendances as a continuous variable, to allow those with no previous admissions to differ systematically.

Where demographics (deprivation, sex and ethnicity) were recorded in both admission and ED encounters, admission data was retained in cases of disagreement (0·23%, 0·00%, 0·21% for deprivation, sex and ethnicity respectively). Ethnicity was categorised as either white or non-white due to sparse representation of individual minority ethnic groups.

Where multiple possible sources of infection were identified by the bidirectional encoder representations from transformers (BERT) model: if unclear and a specific source, the specific source was used; if two or more specific sources were flagged, the patient was assigned to unclear source; if there were no recorded antibiotic administrations, unclear source was also assigned. Infections categorised by the BERT model as ear nose and throat, orthopaedic, prophylaxis and neurological were recategorized as other specific, due to low numbers in each group. Unclear infection source was used as the reference level.

To reduce the influence of outliers, distributions of continuous variables were visually inspected, capping at appropriate upper and lower bounds (up to 5^th^ and 95^th^ percentiles), unless there was a natural zero or upper limit.

Collinearity between pairs of continuous variables was assessed using Spearman rank correlation coefficient, aiming to include only one of each pair of variables with correlation >0·8. However, all pairwise comparisons demonstrated correlation <0·8.

Missingness was rare (2·3% missing at least one covariate value) and only observed for chloride, bicarbonate and Index of Multiple Deprivation (IMD) decile. For chloride and bicarbonate, these were likely due to technical errors in blood gas analysis. As IMD decile is derived from residential (post-code) data, missingness here may be due to homelessness or non-UK residency, and is thus unlikely to be amenable to standard imputation procedures.

**Statistical Analysis**

All statistical analysis was conducted in R, with specific packages detailed below.

To assess non-linear relationships between each continuous variable and mortality, we compared generalised linear models using natural cubic splines, generated via the *splines* package, with 1-3 degrees of freedom, versus the linear model. We selected the model with the lowest Bayesian Information Criterion (BIC), unless a simpler model had a BIC <2 higher. Simpler models were also used, where visual inspection of the fitted relationships suggested overfitting, characterised by implausible oscillations in the estimated effects.

A directed acyclic graph (DAG) describing the presumed causal relationships between timely active treatment, death and confounders was produced from prior exploration of the literature and clinical insight, using the software *DAGitty* (supplementary figure 2). Using the backdoor criteria, the minimal adjustment set was inferred to be: Acuity on arrival, age, baseline comorbidity, ethnicity, immunocompromise, organ dysfunction, causative pathogen, previous hospital attendance, socioeconomic status, sex, and source of infection. Of the variables prognostic for mortality selected through backwards elimination, NEWS2 score, lactate, and pH were taken to be indicators of acuity; NEWS2, lactate, pH, creatinine, international normalised ratio (INR) as indicators of organ dysfunction; lactate, pH, chloride, glucose, bicarbonate as indicators of metabolic disturbance. Age, sex, emergency admissions in the last year and socioeconomic status (IMD) were directly measured. Immunocompromise and ethnicity were not captured by these covariates, and albumin alone was judged to be insufficient to reflect comorbidity. Thus, ethnicity and Charlson comorbidity score were reintroduced, the latter of which captures several causes of immunosuppression.

Prior to fitting the propensity score model, non-linearity between the confounders and the exposure (timely treatment) were assessed as above. As no evidence of non-linearity was found, all variables in this model were represented with linear terms.

Outcome (Cox and Fine-Gray) regression models were fitted in R using *survival*. Marginalisation used the Breslow estimator of cumulative hazard to estimate cumulative incidence through 72h, under counterfactual treatment regimens i.e. where all patients in the pseudopopulation had timely treatment set to active and inactive.

Where IPTW was used with all patients who received timely treatment, alternative capping limits for extreme weights were implemented up to 10^th^ and 90^th^ percentiles. These sensitivity analyses aimed to explore how much of the observed differences in effect estimates in these populations was plausibly due to instability from large weights versus population heterogeneity. A comparison of baseline characteristics between encounters with overlapping and non-overlapping propensity scores is given in supplementary table 3.

IPTW analysis was restricted to only cases where timely treatment was given. This, along with further restriction to the region of common support, resulted in sparse event counts within certain pathogen groups in the final analysis population. Thus, where multivariate adjustment was included in addition to IPTW, *Enterococcus* spp., beta-haemolytic *Streptococci* and *S. aureus* were collapsed into “other”, to improve stability of estimates.

To provide a more direct comparison to the previous literature where active treatment has been compared to no active treatment (aggregated inactive or no timely treatment), we attempted to repeat the IPTW methodology with these two treatment groups combined, using the same propensity score restrictions and capping of extreme weights. However, despite good propensity score overlap, post-weighting covariate balance was very poor, precluding further analysis (supplementary figure 3). Similarly, it was not possible to evaluate active vs no timely treatment with IPTW due to extreme propensity scores and limited overlap – 43% of patients receiving active treatment had propensity scores <0·01, compared with 0 patients receiving no timely treatment (supplementary figure 4).

Exploration of long-term outcomes and possible catchup mortality was evaluated by extending the follow-up horizon to 1 year. Additionally, a piecewise model was fit to estimate associations between inactive versus active empirical treatment and mortality over follow up periods of 3, 7, 30 and 365 days conditional on survival to the end of the preceding follow-up window.

Sensitivity analysis of secondary outcomes included multivariate adjustment with/without IPTW. The same stepwise process of covariate selection as conducted with mortality was repeated for each of the secondary outcomes, using a Fine-Gray model as the underlying outcome model, using *cmprsk*. The union of risk factors in the original propensity model and identified through this stepwise approach were included in the outcome model (fit using *survival)*, to allow adjustment for risk factors specific to the outcome of interest. To inform sensitivity analysis with respect to time horizons, the distribution of time to event for each outcome was inspected. From this, it was judged that the risk difference for successful discharge should also be evaluated at 7 days, due to the small proportion of discharges occurring prior to 72h.

When simulating candidate empirical regimens, treatment activity was determined as described above for the primary exposure. However, where it was not possible to directly determine susceptibility or infer from available information/expert rules, the regimen was assumed to provide inactive treatment.

When allocating broader-spectrum empirical treatment according to baseline risk, baseline risk was defined as the predicted probability of 72h mortality under inactive treatment, with treatment allocated to patients with the highest predicted risk. In the absence of interaction terms in the outcome model, the effect from active treatment was assumed to be homogenous across individuals, although absolute mortality benefit could differ according to baseline risk.

**Supplementary Results**

**Population**

Amongst all patients who experienced an event within 30 days of arrival to hospital, median time from arrival to death was 129 hours (interquartile range IQR 30-313); for critical care admission 10 hours (6-20); for successful discharge 126 hours (57-256). Amongst patients who received active or inactive timely treatment, median time to the first dose of antibiotic was 77 minutes (49-117) (supplementary figure 5).

**Effect of timely inactive vs active treatment**

For conventionally adjusted, non IPTW, Cox regression using covariates identified through backwards elimination, supplementary figure 6 shows effects of linear and categorical covariates with the plotted functional form for included non-linear terms in supplementary figure 7. This model estimated the hazard ratio (HR) for inactive treatment versus active treatment to be 1·81 (95% CI: 1·32-2·48) and for no timely treatment HR 1·15 (0·75-1·76). Global proportional hazards (PH) violations were observed (p=0·009), driven by bicarbonate (p=0·001), glucose (p=0·037) and lactate (p=0·0001). Fitting a flexible parametric model with time-varying components for each of these variables exhibiting PH violations estimated for inactive treatment HR 1·76 (1·38-2·20) and for no timely treatment HR 1·12 (0·77-1·55).

**Sensitivity Analysis**

For secondary outcomes, multivariate Fine-Gray regression was performed with the union of risk factors identified from backwards elimination for the specific outcome and those specified in the propensity model. Backwards elimination identified risk factors for successful discharge as: age, out of hours presentation, C-reactive protein, albumin, haemoglobin, pathogen group, infection source, Elixhauser score, Lactate, chloride, platelets and bicarbonate. For critical care admission these were: age, Charlson score, Elixhauser score, timely treatment, presentation to ED, number of emergency admissions in the last year, NEWS2 score, chloride, lactate, white cell count, urea, bilirubin, infection source, INR, albumin and bicarbonate.

Estimates from conventionally adjusted, unweighted analysis for each outcome amongst all eligible encounters (active, inactive and no timely treatment given) is shown in supplementary table 5. Additionally, estimates in the common overlap population, using the same propensity score model, but subsequent adjustment for the union of covariates used in the propensity score model and identified separately through backwards elimination for each outcome in the outcome regression model are shown in supplementary table 6.

Effect sizes for outcomes at alternative follow-up horizons are given in supplementary table 7.

**Supplementary Tables**

| **Study** | **Population** | **Pathogens** | **Treatment Window** | **Comparator to active treatment** | **Outcome follow-up** | **Statistical Model** | **Estimate (95% CI)** |
| --- | --- | --- | --- | --- | --- | --- | --- |
| **Ya-Ching et al 2026**^1^ | Treatment-naïve adults presenting to ED | Aerobic bacteraemia | 24h | Inactive or no treatment | 30 days | Cox Regression | HR 3·16 (2·18-4·40) |
| **Ya-Ching et al 2026**^1^ | Treatment-naïve adults presenting to ED | Aerobic bacteraemia | 24h | Inactive or no treatment | 30 days | Cox Regression | HR 1·51 (1·29-1·81) |
| **Huang et al 2026**^2^ | Adults with cirrhosis presenting to ED | Any BSI | 24h from ED arrival | Inactive or no treatment | 30 day | Cox Regression with propensity score matching | HR 1·69§ (p=0·001) |
| **Huang et al 2026**^2^ | Adults without cirrhosis presenting to ED | Any BSI | 24h from ED arrival | Inactive or no treatment | 30 day | Cox Regression with propensity score matching | HR 1·49§ (p=0·02) |
| **Capsoni et al 2024**^3^ | Adults presenting to ED | All pathogens | Given in ED | Inactive treatment | In hospital | Logistic regression | OR 1·43 (0·77-2·50) |
| **Hung et al 2022**^4^ | Adults aged 45-64, with blood cultures obtained in ED | All BSI | 24h from ED arrival | Inactive, no treatment, inappropriate route or dose | 30 day | Propensity score matched logistic regression | OR 1·73 (1·01-2·96) |
| **Hung et al 2022**^4^ | Adults aged 65-74, with blood cultures obtained in ED | All BSI | 24h from ED arrival | Inactive, no treatment, inappropriate route or dose | 30 day | Propensity score matched logistic regression | OR 1·84 (1·07-3·17) |
| **Hung et al 2022**^4^ | Adults aged >74, with blood cultures obtained in ED | All BSI | 24h from ED arrival | Inactive, no treatment, inappropriate route or dose | 30 day | Propensity score matched logistic regression | OR 1·87 (1·09-3·21) |
| **Aryee et al 2020**^5^ | Hospitalised adults | E. coli, K. pneumoniae, P. aeruginosa | +/- 1 day from admission | Inactive or not IV | In hospital | Logistic regression | OR 4·03 (0·96-16·86) |
| **Lee et al 2020**^6^ | Adults presenting to ED | S. aureus | 24h | Inactive or no treatment | 28 day | Logistic regression | OR 2·23 (1·25-3·96) |
| **Lee et al 2020**^6^ | Adults presenting to ED | Streptococci | 24h | Inactive or no treatment | 28 day | Logistic regression | OR 2·88 (0·85-9·86) |
| **Lee et al 2018**^7^ | Adults with blood cultures obtained in ED | ESBL producing *E. coli, Klebsiella spp., Proteus mirabilis* | 24h after culture collection | Inactive or no treatment | 28 day | Logistic regression | OR 2·17 (1·19-3·93) |
| **Lee et al 2017**^8^ | Adults with blood cultures obtained in ED | All BSI | 6h after ED arrival* | Inactive, no treatment, incorrect dose or route | 28 day | Cox regression | HR 1·54 (1·22-1·96) |
| **Supplementary table 1**. Studies published January 2016 to September 2026 examining harm from inactive treatment in community-onset bloodstream infections (BSI). Where treatment windows are presented with out a reference point, this reflects ambiguity in the study. § estimates were published without confidence intervals. * several estimates were provided with equal prominence in this study, exploring different treatment windows. ED, emergency department; HR, hazard ratio; OR, odds ratio; IV, intravenous. | | | | | | | |

| **Study** | **Population** | **Pathogens** | **Treatment Window** | **Comparator** | **Outcome follow-up** | **Statistical Model** | **Estimate (95% CI)** |
| --- | --- | --- | --- | --- | --- | --- | --- |
| **Kim et al 2026**^9^ | Patients presenting to ED | Monomicrobial bacteraemia | 24h from presentation | Inactive or no treatment | 28 days | Logistic Regression | OR 1·81 (0·86-3·70) |
| **Awadh et al 2026**^10^ | Adults and children | Aeromonas (monomicrobial) | Prior to AST result | Inactive or no treatment | 30 days | Logistic Regression | OR 12·4 (2·1-73·8) |
| **Vera et al 2026**^11^ | Hospitalised adults with any malignancy and first episode of bacteraemia | Any BSI | Prior to AST result | Inactive or no treatment | 48 hours | Poisson Regression | RR 3·33 (1·67-5·00) |
| **Walker et al 2026**^12^ | Adults who received at least 3 consecutive days of DTR-active antibiotic therapy | DTR Gram-negative infections | On or before day of culture collection | Inactive only | In Hospital | Generalised linear mixed model | OR 1·12 (0·91-1·38) |
| **Atamna et al 2026**^13^ | Hospitalised adults | Klebsiella spp. | 24h from blood culture collection | Inactive or no treatment | 30 day | Logistic regression | OR 1·69 (1·32-2·17) |
| **Alwashaish et al 2025**^16^ | Hospitalised adults | Any BSI | 24h from blood culture collection | Inactive or no treatment | 30 day | Logistic regression | OR 2·3  (1·6-3·4) |
| **Atamna et al 2025**^15^ | Hospitalised Octogenarians | E. Coli | 24h from culture collection | Inactive or no treatment | 30 day | Logistic | OR 0·91 (0·55-1·56) |
| **Foo et al 2025**^14^ | Hospitalised patients | Enterobacterales | Prior to AST result | Inactive or no treatment | 30 day | Cox | HR 1·26  (0·3-2·0) |
| **Atamna et al 2025**^17^ | Hospitalised patients | Carbapenem-resistant A. baumannii | 24h from blood culture collection | Inactive or no treatment | 30 day | Logistic | OR 2·78 (0·98-7·69) |
| **Rinaldi et al 2025**^18^ | Hospitalised adults | E. faecium | 48h | Inactive or no treatment | 30 day | Cox | HR 1·16 (0·78-1·74) |
| **Bussini et al 2025**^19^ | Hospitalised adults | Monomicrobial enterococcal BSI | 24h from onset | Inactive or no treatment | 14 day | Cox with IPTW | HR 1·25 (0·91-1·69) |
| **Bussini et al 2025**^19^ | Hospitalised adults | Monomicrobial enterococcal BSI | 24h from onset | Inactive or no treatment | 30 day | Cox with IPTW | HR 1·20 (0·93-1·56) |
| **Allel et al 2024**^20^ | Hospitalised adults | Monomicrobial BSI | 48h from blood culture collection | Inactive or no treatment | In hospital | Logistic with IPTW | OR 1·24 (1·06-1·47) |
| **Riano et al 2025**^21^ | Adults with febrile neutropenia and haematological malignancy | Gram-negative BSI | 48h from onset of BSI | Inactive or no, or not IV | 30 day | Logistic | RR 2·02 (0·71-5·53) |
| **Cheng et al 2024**^22^ | Hospitalised adults | K pneumoniae | Prior to AST result | Inactive or no treatment | 28 day | Logistic | OR 6·76 (1·99-23·8) |
| **Park et al 2024**^23^ | Adults with haematological cancer | All pathogens | 72h | Inactive or no treatment | 30 day | Logistic | OR 2·38 (1·11-5·13) |
| **Wang et al 2024**^24^ | Adults with acute leukaemia | Gram-negative BSI | 48h | Inactive or no treatment | 30 day | Logistic | OR 3·14 (1·17-8·42) |
| **Ma et al 2024**^25^ | Adults with haematological malignancy | K. Pneumoniae | Same day or day after culture | Inactive | 30 day | Cox regression | OR 4·48 (2·17-9·23) |
| **Xu et al 2023**^26^ | Adults receiving antibiotics within 48h of sampling | Monomicrobial Gram-negative BSI | 24-52h | Variable depending on pathogen | In hospital | Cox | HR 1·82 (1·19-2·86) |
| **Herrera et al 2023**^27^ | Adults with solid organ transplants | P. aeruginosa | 24h | Inactive, no treatment, not IV or incorrect dose | 30 day | Logistic | OR 1·92 (1·33-2·86) |
| **Garcia-Rogriguez et al 2023**^28^ | Hospitalised adults | All bacteria | Prior to AST results | Inactive or none | 30 day | Logistic | OR 1·32 (1·11-1·54) |
| **Ohnuma et al 2023**^29^ | Hospitalised adults | Gram negative bacilli | Same day or day after culture | Inactive or no treatment | In hospital | Logistic | OR 1·92 (1·47-1·75) |
| **Ohnuma et al 2023**^29^ | Hospitalised adults | Gram positive cocci | Same day or day after culture | Inactive or no treatment | In hospital | Logistic | OR 1·67 (1·28-2·13) |
| **Ababneh et al 2022**^30^ | Adult ICU patients who received antibiotics | All BSI | 24h from culture | Inactive or no treatment | 14 day | Logistic | OR 1·79 (1·10-2·86) |
| **Yoon et al 2022**^31^ | Adults who received co-amoxiclav | E. Coli | 12h before to 24h after culture | Inactive | 30 day | Cox | HR 1·27 (0·83-1·93) |
| **Ayaz et al 2022**^32^ | Adults with haematological malignancy | All BSI | Prior to AST results | Inactive or no treatment | 30 day | Logistic regression | OR 16·67 (1·25-250) |
| **Albasanz-Puig et al 2022**^33^ | Adult onco-haematological neutropenic patients | P. Aeruginosa BSI | Prior to AST results | Inactive, no treatment or aminoglycoside monotherapy | 30 day | Cox regression | HR 1·44 (1·01-2·03) |
| **Man et al 2021**^34^ | Hospitalised adults | K. Pneumoniae | 24h after culture collection | Inactive or no treatment | 30 day | Cox regression | HR 2·45 (1·93-3·12) |
| **Chen et al 2021**^35^ | Hospitalised adults | Monomicrobial carbapenem-resistant Enterobacteriaceae | Prior to AST results | Inactive or no treatment | 30 day | Logistic regression | OR 7·75 (1·60-37·0) |
| **Baltas et al 2021**^36^ | Hospitalised adults | E. coli, K. pneumoniae, P. aeruginosa | At the point of blood culture | Inactive or no treatment | 30 day | Cox regression | HR 1·68 (1·19-2·38) |
| **Kadri et al 2021**^37^ | Hospitalised adults | Monomicrobial BSI | Day of culture collection | Inactive | In hospital | Cox regression | HR 1·46 (1·28-1·66) |
| **Chen et al 2020**^38^ | Adults presenting to ED | E. coli, K. pneumoniae | 6h from arrival to ED | Inactive | In hospital | Logistic regression | OR 1·29 (0·90-1·84) |
| **Lambregts et al 2020**^39^ | Hospitalised adults | Monomicrobial BSI | 6h from culture collection | Inactive or no treatment | 14 day | Propensity score matched logistic regression | OR 1·30 (0·54-2·33) |
| **Papadimitriou-Olivgeris et al 2020**^40^ | Adults admitted to ICU | Gram-positive BSI | 72h from culture collection | Inactive or none | 14 day | Logistic regression | OR 5·0  (1·45-16·7) |
| **Katsarou et al 2020**^41^ | Hospitalised patients, excluding ambulatory care | S. Aureus BSI | 48h from onset of symptoms | Inactive or no treatment | 30 day | Logistic regression | OR 5·78 (1·38-24·4) |
| **Tang et al 2020**^42^ | Adults with haematological malignancy and neutropenic fever | Gram-negative BSI | 72h from BSI suspicion | Inactive | 7 day | Logistic regression | OR 4·86 (1·54-15·3) |
| **Martinez-Nadal et al 2019**^43^ | Adults with onco-haematological malignancy and neutropenia | P. aeruginosa | At febrile neutropenia onset | Inactive or no treatment | 30 day | Logistic regression | OR 3·02 (1·29-7·07) |
| **Schuttevaer et al 2019**^44^ | Adults presenting to ED | All bacterial BSI | Administered in ED | Inactive, no treatment or not IV | 30 day | IPTW logistic regression | OR 1·03 (0·76-1·40) |
| **Patolia et al 2018^45^** | Hospitalised adults | Gram-negative bacilli | 24h after culture collection | Inactive or no treatment | 30 day | Logistic | OR 7·59 (1·68-34·3) |
| **Yamaga et al 2018**^46^ | Patients admitted to ICU | All BSI | 24h | Inactive or no treatment | 60 day | Logistic regression | OR 23·3 (4·35-212) |
| **Park et al 2018^47^** | Adults with bacteraemic pneumonia | Carbapenem-resistant *Acinetobacter baumanii* complex | 5 days from culture collection | Inactive, none or <48h treatment | 28 day | Cox regression | HR 3·24 (1·94-5·42) |
| **Xie et al 2017**^48^ | Adults with liver cirrhosis | All BSI | 24h from culture collection | Inactive or no treatment | 30 day | Logistic regression | OR 8·28 (5·46-12·55) |
| **Man et al 2017**^49^ | Hospitalised adults | K. Pneumoniae | 24h from culture collection | Inactive or no treatment | 30 day | Cox regression | HR 1·72 (1·27-2·32) |
| **Gradel et al 2017**^50^ | Hospitalised patients | All BSI | Prior to AST result | Inactive or not IV | 30 day excluding deaths within 48h | Logistic regression | OR 0·85 (0·70-1·02) |
| **Savage et al 2016**^51^ | Patients admitted to ICU | All BSI | Within 1 day of culture collection | Inactive or no treatment | In hospital | Logistic | OR 1·02 (0·70-1·48) |
| **Fitzpatrick et al 2016**^52^ | Hospitalised adults | Gram-negative BSI | Day of blood culture collection | Inactive, no treatment or not IV | 7 day | Logistic regression | OR 0·82 (0·35-1·94) |
| **Migiyama et al 2016**^5^**^3^** | Hospitalised adults | P. Aeruginosa | 48h from culture collection | Inactive, no treatment, incorrect dose | 30 day | Cox regression | HR 4·76 (1·96-11·1) |
| **Supplementary table 2.** Studies published January 2016 to September 2026 examining harm from inactive treatment in community and hospital-onset bloodstream infections (BSI). Where treatment windows are presented without a reference point, this reflects ambiguity in the study. ED, emergency department; HR, hazard ratio; OR, odds ratio; IV, intravenous; ICU, intensive care unit. | | | | | | | |

|  |  | **Overlapping PS** | **PS <0·05** | **PS >0·6** |
| --- | --- | --- | --- | --- |
|  | Number of encounters (row %) | 2702 (80·8%) | 527 (15·8%) | 116 (3·5%) |
| **Demographics** | Age (years) | 78·6 (67·9-86·0) | 74·2 (59·9-84·1) | 79·3 (71·3-87·0) |
|  | Male Sex | 1556 (67·6%) | 304 (57·7%) | 74 (63·8%) |
|  | White Ethnicity | 2172 (80·4%) | 446 (84·6%) | 95 (81·9%) |
|  | Index of multiple deprivation decile | 8 (6-9) | 8 (6-9) | 8 (6-9) |
| **System Factors** | Acute admissions in last year§ | 2 (1-3) | 1 (1-2) | 2 (1-4) |
| **Clinical scores** | NEWS2 | 5 (3-7) | 6 (4-8) | 5 (3-7) |
|  | Charlson | 2 (1-4) | 2 (1-4) | 2 (1-4) |
| **Blood gas parameters** | Lactate (mmol/L) | 2·2 (1·4-3·7) | 2·3 (1·6-3·8) | 1·9 (1·3-2·9) |
|  | pH | 7·42 (7·37-7·46) | 7·42 (7·39-7·46) | 7·41 (7·35-7·44) |
|  | Bicarbonate (mmol/L) | 23·8 (21·5-25·7) | 24·0 (21·9-25·8) | 24·1 (21·3-25·5) |
|  | Glucose (mmol/L) | 7·1 (6·0-9·1) | 7·5 (6·2-10·1) | 6·9 (5·9-8·4) |
|  | Chloride (mmol/L) | 102 (99-106) | 102 (99-105) | 103 (98-106) |
| **Biochemistry** | Creatinine (μmol/L) | 82 (65-110) | 82 (63-112) | 88 (65-131) |
|  | Albumin (g/L) | 31 (25-36) | 31 (26-36) | 30 (25-35) |
| **Haematology** | INR | 1·1 (1·0-1·2) | 1·1 (1·0-1·2) | 1·1 (1·0-1·2) |
| **Pathogen Group** | Enterobacterales | 1854 (68·6%) | 0 (0·0%) | 0 (0·0%) |
|  | Staph. Aureus | 84 (3·1%) | 152 (28·8%) | 0 (0·0%) |
|  | Beta-haemolytic Streps | 21 (0·8%) | 307 (58·3%) | 0 (0·0%) |
|  | Enterococcus | 0 (0·0%) | 0 (0·0%) | 69 (59·5%) |
|  | P. aeruginosa | 100 (3·7%) | 0 (0·0%) | 24 (20·7%) |
|  | Polymicrobial | 232 (8·6%) | 0 (0·0%) | 23 (19·8%) |
|  | Other | 411 (15·2%) | 68 (12·9%) | 0 (0·0%) |
| **Infection Source** | Unclear | 1430 (52·9%) | 380 (72·1%) | 42 (36·2%) |
|  | Urinary | 492 (18·2%) | 50 (9·5%) | 18 (15·5%) |
|  | Respiratory | 459 (17·0%) | 48 (9·1%) | 42 (36·2%) |
|  | Abdominal | 199 (7·4%) | 13 (2·5%) | 2 (1·7%) |
|  | Skin/Soft tissue | 74 (2·7%) | 23 (4·4%) | 6 (5·2%) |
|  | Other specific | 48 (1·8%) | 13 (2·5%) | 6 (5·2%) |
| **Supplementary table 3.** Comparison of baseline characteristics amongst patients with overlapping and non-overlapping propensity (of receiving inactive treatment) scores, for covariates included in the propensity score model. PS, propensity score; NEWS2, national early warning score 2; INR, international normalised ratio. | | | | |

| **Capping limits** | **Population** | **Marginal Risk Difference** | **Marginal Relative Risk** |
| --- | --- | --- | --- |
| **0·01, 0·99** | All Timely Treated | 2·8% (0·5-5·3%) | 1·45 (1·08-1·92) |
| **0·05, 0·95** | All Timely Treated | 3·4% (1·3-5·8%) | 1·56 (1·20-2·03) |
| **0·1, 0·9** | All Timely Treated | 3·6% (1·6-6·0%) | 1·60 (1·24-2·08) |
| **Supplementary table 4.** Marginal effect estimates for 72h mortality in all encounters receiving active or inactive treatment, with varying capping limits for extreme stabilised weights. | | | |

| **Outcome** | **Population** | **Model** | **Inactive vs Active Estimate (95% CI)** | **Delayed vs Active Estimate (95% CI)** |
| --- | --- | --- | --- | --- |
| **Mortality** | All complete cases | Cox aHR | 1·81 (1·32, 2·48) | 1·14 (0·74, 1·75) |
|  |  | FPM aHR* | 1·76 (1·38, 2·20) | 1·09 (0·75, 1·51) |
|  |  | Marginal RD | 3·0% (1·1, 4·9%) | 0·6% (-1·4, +2·9%) |
|  |  | Marginal RR | 1·56 (1·19, 2·00) | 1·11 (0·75, 1·58) |
| **Critical Care Admission** | All complete cases | Fine-Gray sHR | 0·82 (0·54, 1·24) | 0·64 (0·40, 1·02) |
|  |  | Marginal RD | -1·0% (-2·9, +1·0%) | -2·4% (-4·1, -0·3%) |
|  |  | Marginal RR | 0·84 (0·57, 1·17) | 0·62 (0·40, 0·95) |
| **Successful discharge** | All complete cases | Fine-Gray sHR | 0·87 (0·70, 1·07) | 1·10 (0·92, 1·32) |
|  |  | Marginal RD | -2·4% (-5·7, +1·1%) | 1·7% (-1·8, +5·1%) |
|  |  | Marginal RR | 0·89 (0·74, 1·05) | 1·08 (0·92, 1·25) |
| **Supplementary table 5.** Marginal effect estimates for 72h outcomes using a conventionally adjusted, unweighted outcome model, in all encounters receiving active, inactive or no timely treatment. * time varying effects were included for pH, lactate, glucose, bicarbonate and Charlson score, which showed proportional hazards violations in the Cox model (p<0·05). FPM, flexible parametric model; aHR, adjusted hazard ratio; sHR, subdistribution hazard ratio; RD, risk difference; RR, relative risk. | | | | |

| **Outcome** | **Population** | **Model** | **Inactive vs Active Estimate (95% CI)** |
| --- | --- | --- | --- |
| **Mortality** | Common overlap | Marginal RD | 4·4% (2·3, 7·5%) |
|  |  | Marginal RR | 1·83 (1·41, 2·56) |
| **Critical care admission** | Common overlap | Marginal RD | -1·9% (-3·9, +0·2%) |
|  |  | Marginal RR | 0·71 (0·44, 1·03) |
| **Successful Discharge** | Common overlap | Marginal RD | -2·9% (-6·8, +1·0%) |
|  |  | Marginal RR | 0·86 (0·69, 1·05) |
| **Supplementary table 6.** Marginal effect estimates for outcomes at 72h using a weighted and conventionally adjusted outcome model, in the common overlap population. | | | |

| Outcome | Follow up period | Marginal Risk Difference (95% CI) | Marginal Relative Risk (95% CI) |
| --- | --- | --- | --- |
| **Mortality** | 24h | 3·2% (1·5, 5·7%) | 2·29 (1·54, 3·81) |
|  | 48h | 3·7% (1·8, 6·9%) | 1·82 (1·37, 2·74) |
|  | **72h** | **4·4% (2·3, 7·7%)** | **1·82 (1·40, 2·58)** |
|  | 7d | 3·1% (1·4, 5·8%) | 1·54 (1·24, 2·09) |
|  | 30d | 1·2% (-0·1, +3·0%) | 1·20 (0·99, 1·51) |
|  | 1y | 0·9% (0·1, 2·2%) | 1·15 (1·02, 1·34) |
| **Successful discharge** | **72h** | **-2·5% (-6·3, +1·7%)** | **0·88 (0·71, 1·08)** |
|  | 7d | -7·0% (-11·9, -2·1%) | 0·86 (0·76, 0·96) |
| **Supplementary table 7.** Marginal effect estimates for outcomes at alternative follow-up horizons, in the common overlap population. | | | |

**Supplementary Figures**

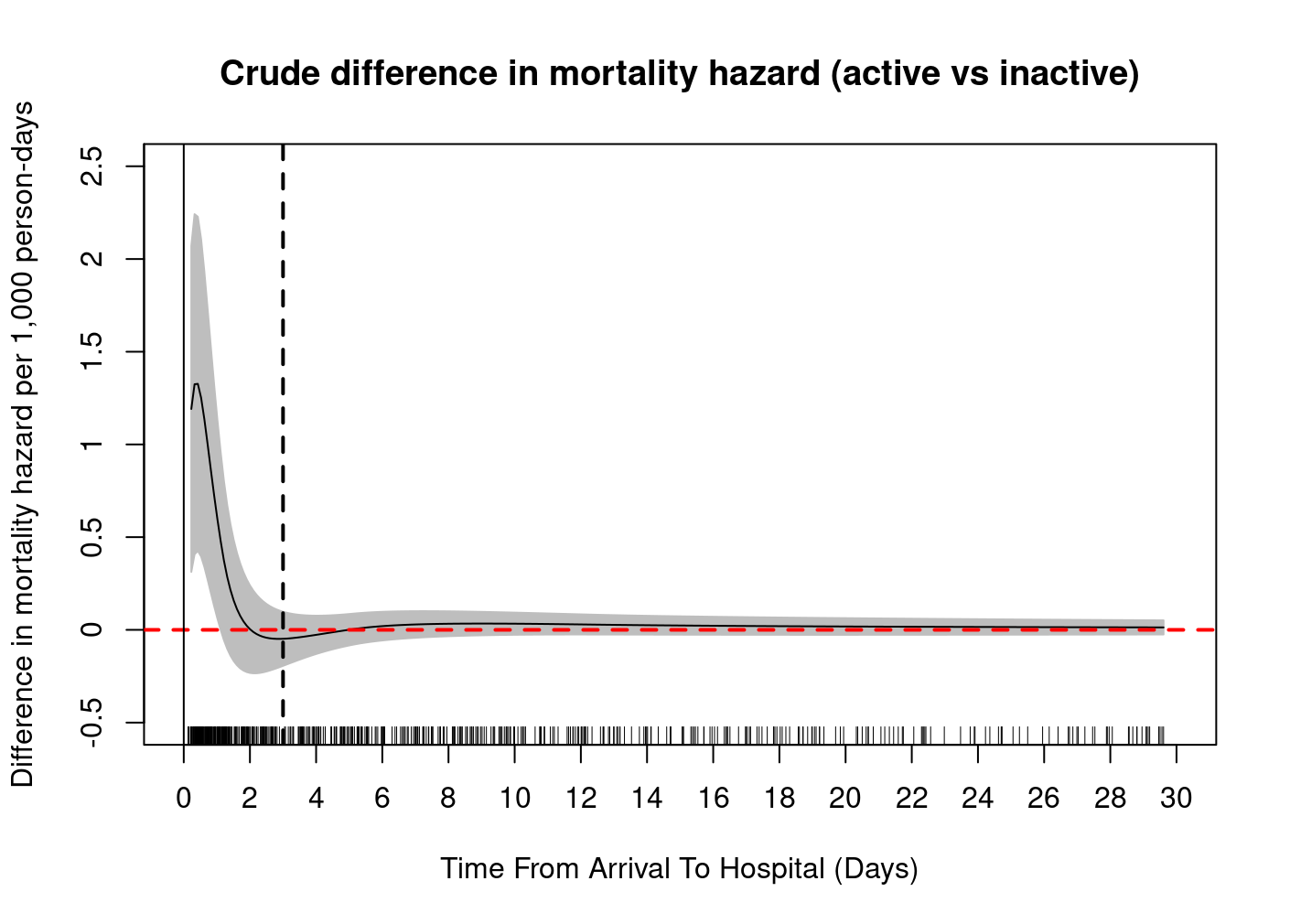

**Supplementary figure 1**. Unadjusted difference in mortality hazard rates between inactive and active timely treatment over 30 days, estimated using a flexible parametric model fitted to all eligible patients, without inverse probability of treatment weighting. Time at risk started at 3h from arrival to hospital. No risk difference and 72h are shown by red dashed black lines, respectively.

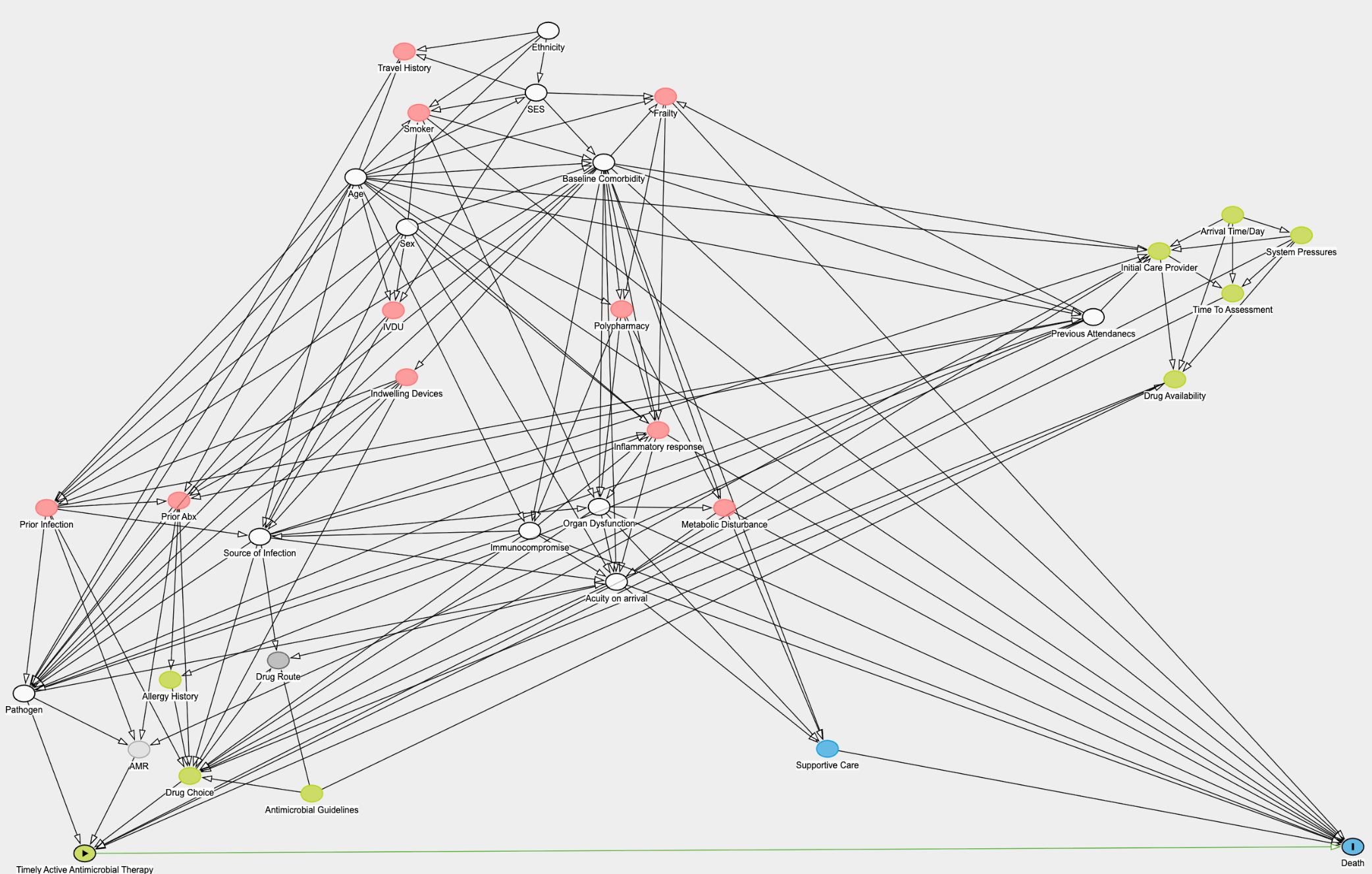

**Supplementary figure 2.** Directed acyclic graph of presumed causal relationships between potential confounders. White nodes represent the minimal adjustment set; green are non-confounding exposures, blue are outcomes/mediators, pink are mediators not in the minimal adjustment set, grey represents unmeasured variables. SES, socio-economic status; IVDU, intravenous drug use; Abx, antibiotics; AMR, antimicrobial resistance

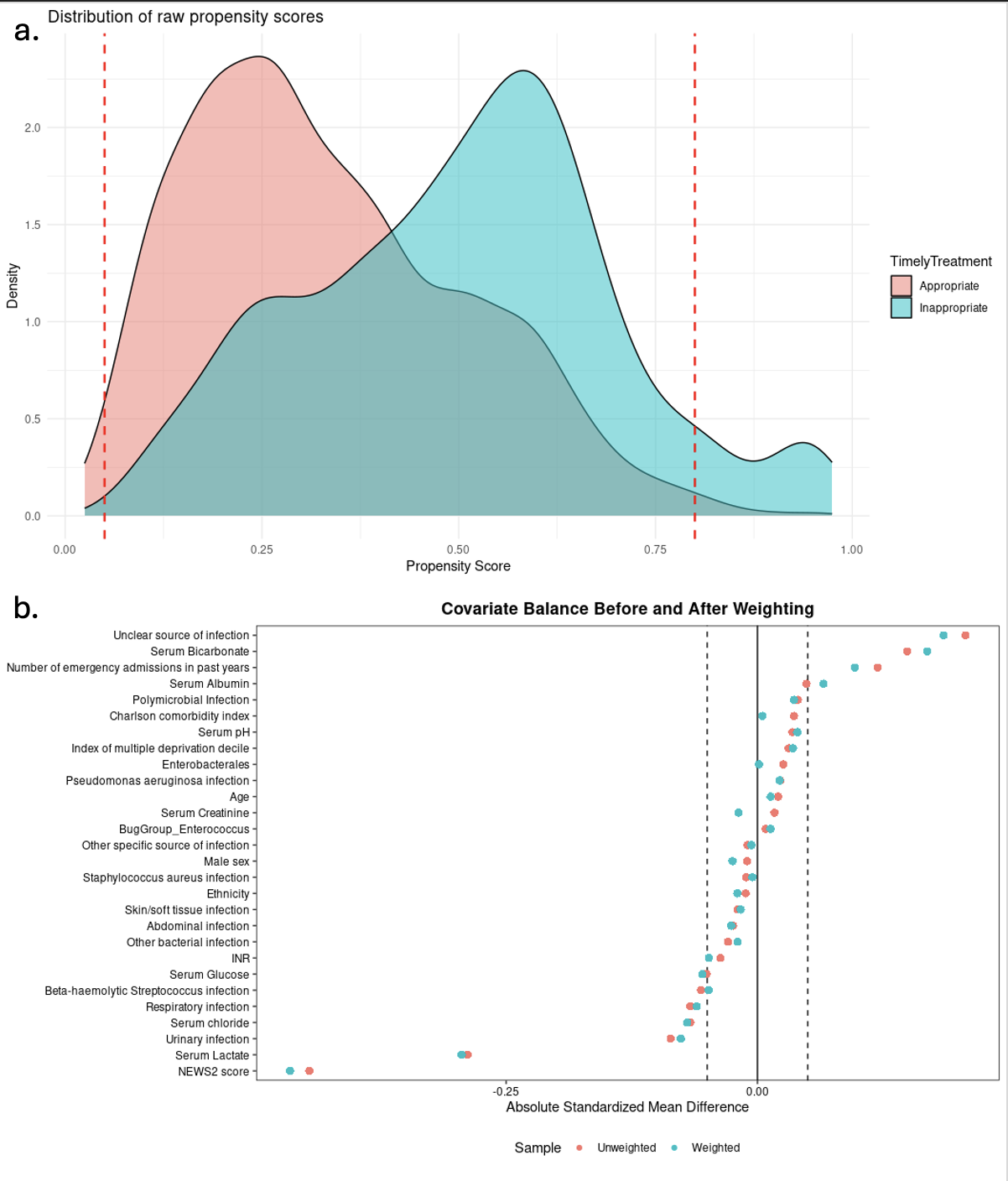

**Supplementary figure 3.** Exploration of using inverse probability of treatment weighting with conventional definitions of appropriate (active) and inappropriate (inactive or none) treatment. (a) Raw propensity of (inappropriate) treatment for all eligible encounters. Propensity score limits of 0·05 and 0·8 shown in red. (b) Standardised mean differences in covariates between treatment groups with overlapping propensity scores before (red) and after (blue) inverse probability of treatment weighting.

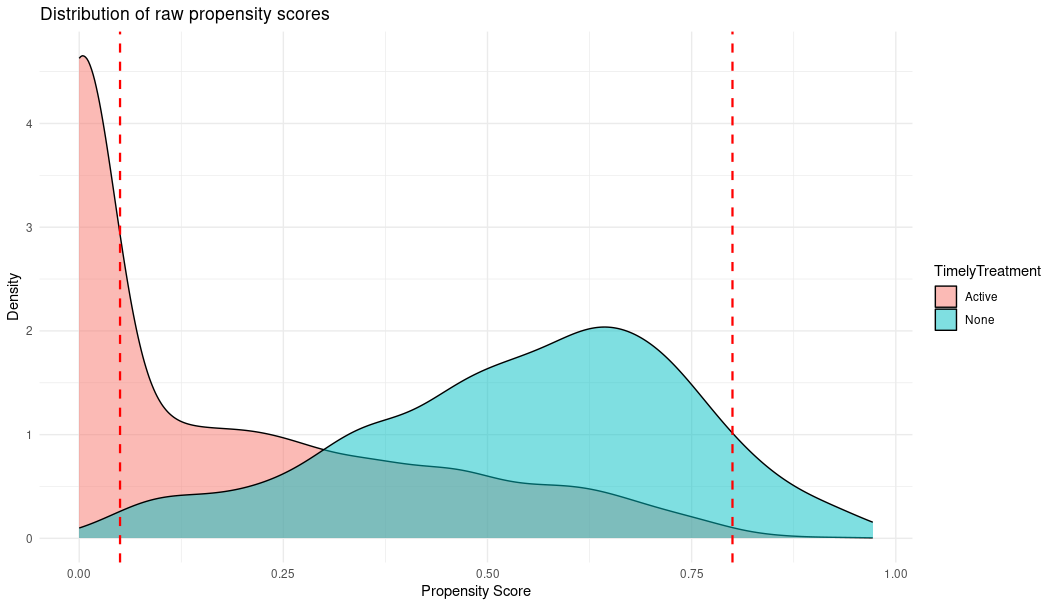

Supplementary figure 4. Raw propensity of (no) treatment scores, comparing encounters receiving active, with those receiving no timely antibiotic treatment. Propensity score limits of 0·05 and 0·6 shown in red.

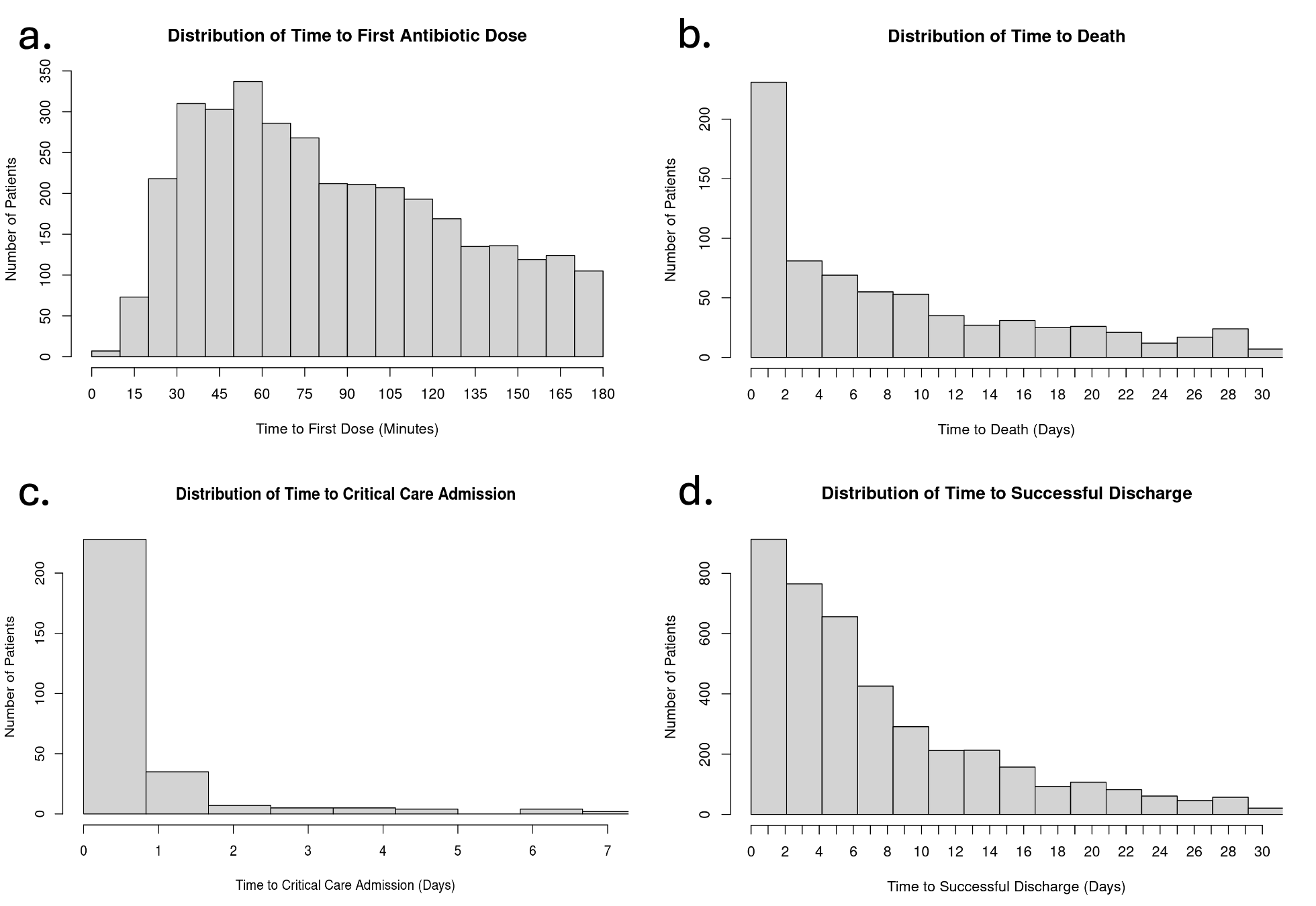

**Supplementary figure 5.** Distribution of time to events for all eligible encounters who survived to 3h from arrival to hospital (a) Distribution of time from arrival to hospital to administration of first dose of any antibiotic. By construction, time to first treatment was only recorded in patients who received at least one dose of antibiotics within 3h. (b-d) Distribution of time to event for primary and secondary outcomes. For secondary outcomes, this is restricted to patients who did not experience the event of interest or a competing event within 3h.

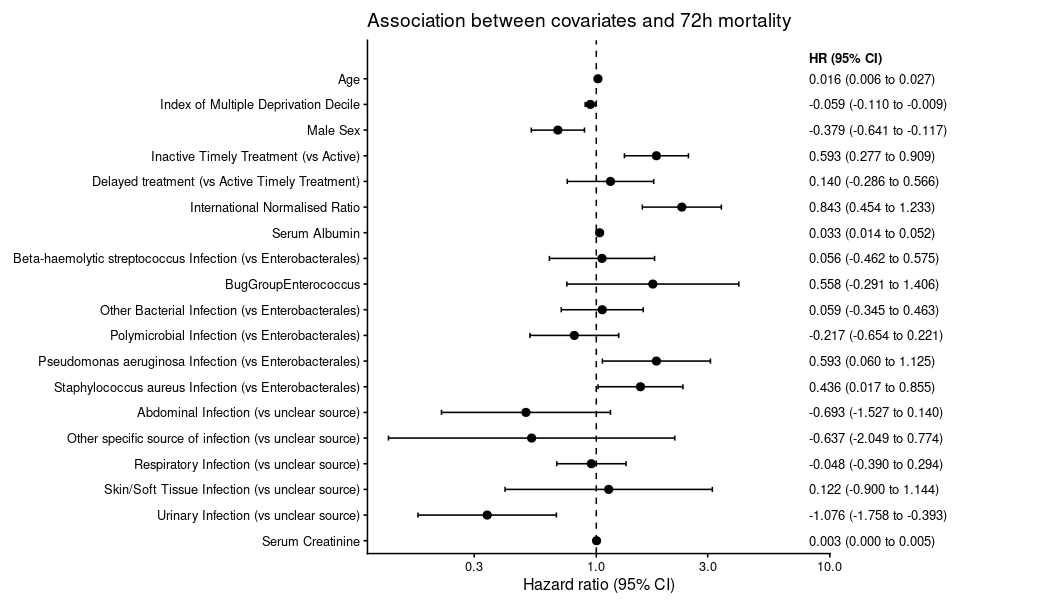

**Supplementary figure 6.** Associations between linear and categorical variables per unit increase and 72h mortality amongst all complete cases in a multivariable model including only variables selected through backwards elimination.

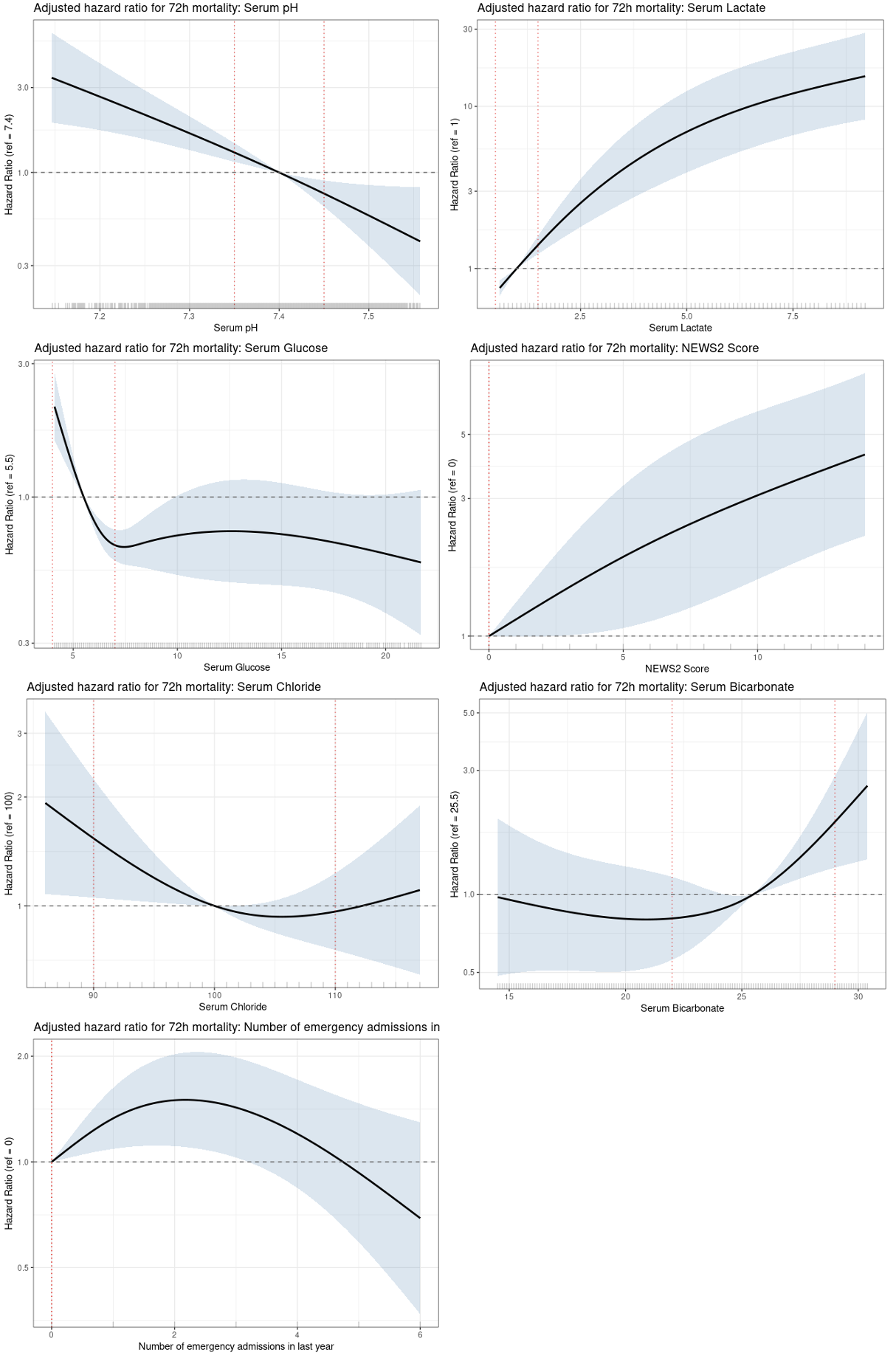

**Supplementary figure 7.** Non-linear associations with mortality, with reference to normal values in model containing all complete cases across all variables selected through backwards elimination.

|  |  | **Percent of patients receiving active treatment** | | |
| --- | --- | --- | --- | --- |
|  |  | 65 | **77** | 85 |
| **Multiplier of confirmed BSI** | 1 | 862 | 567 | 370 |
|  | 2 | 1725 | 1725 | 739 |
|  | **2·9** | 2501 | 1643 | 1072 |
|  | 4 | 3450 | 2267 | 1478 |

**Supplementary figure 8**. Illustrative estimates of annual national excess deaths associated with inactive empirical treatment under alternative assumptions about the population at risk and baseline active-treatment coverage. The population at risk is expressed as a multiple of 56,000 confirmed community-onset BSI cases. Baseline active-treatment coverage ranges from 65% to 85% with 77% representing the observed proportion in the primary propensity-score overlap population. Estimates are calculated using the primary marginal mortality risk differences of 4·4 percentage points.

### Supplementary Data

**Likely contaminants:** ['COAGULASE NEGATIVE STAPHYLOCOCCUS', 'STAPHYLOCOCCUS EPIDERMIDIS(CoNS)', 'MICROCOCCUS LUTEUS', 'STREPTOCOCCUS ORALIS', 'STREPTOCOCCUS MITIS', 'PROPIONIBACTERIUM ACNES', 'STREPTOCOCCI SALIVARIUS', 'BACILLUS SPECIES', 'STREPTOCOCCUS PARASANGUINIS', 'STREPTOCOCCUS SANGUINIS', 'ACINETOBACTER LWOFFII', 'PROPIONIBACTERIUM SPECIES', 'STREPTOCOCCUS VESTIBULARIS', 'CORYNEBACTERIUM STRIATUM', 'STAPHYLOCOCCUS LUGDUNENSIS(CoNS)', 'STAPHYLOCOCCUS SACCHAROLYTICUS', 'CORYNEBACTERIUM SPECIES', 'BREVIBACTERIUM CASEI', 'CORYNEBACTERIUM AFERMENTANS', 'DIPHTHEROIDS', 'FUSOBACTERIUM NUCLEATUM', 'KOCURIA RHIZOPHILA', 'ROTHIA DENTOCARIOSA', 'FINEGOLDIA MAGNA', 'COAGULASE NEGATIVE STAPHYLOCOCCUS 2', 'CORYNEBACTERIUM JEIKEIUM', 'STAPHYLOCOCCUS CAPITIS (CONS)', 'COAGULASE NEGATIVE STAPHYLOCOCCUS 1', 'STAPHYLOCOCCUS SAPROPHYTICUS', 'CORYNEBACTERIUM AURIMUCOSUM', 'BACILLUS CEREUS', 'DERMABACTER HOMINIS', 'MICROCOCCUS SPECIES', 'CORYNEBACTERIUM COYLEAE', 'CORYNEBACTERIUM AMYCOLATUM', 'STAPHYLOCOCCUS HOMINIS', 'CORYNEBACTERIUM MINUTISSIMUM', 'BACILLUS LICHENIFORMIS', 'CORYNEBACTERIUM PSEUDODIPHTHERITICUM', 'GEMELLA MORBILLORUM', 'BACILLUS PUMILUS', 'CORYNEBACTERIUM MUCIFACIENS', 'STAPHYLOCOCCUS WARNERI', 'CORYNEBACTERIUM TUBERCULOSTEARICUM', 'CORYNEBACTERIUM GLUCURONOLYTICUM', 'BACILLUS CIRCULANS', 'COAGULASE NEGATIVE STAPHYLOCOCCUS 3', 'CORYNEBACTERIUM IMITANS', 'STAPHYLOCOCCUS HAEMOLYTICUS', 'STAPHYLOCOCCUS EPIDERMIDIS(CoNS) (2)', 'CORYNEBACTERIUM REIGELII', 'BACILLUS SIMPLEX', 'BACILLUS SPHAERICUS', 'STAPHYLOCOCCUS PETRASII', 'AEROBIC SPORE BEARER', 'BACILLUS MYCOIDES', 'CORYNEBACTERIUM CONFUSUM', 'CORYNEBACTERIUM PROPINQUUM', 'BACILLUS SUBTILIS', 'CORYNEBACTERIUM SIMULANS', 'PROPIONIBACTERIUM GRANULOSUM', 'PROPIONIBACTERIUM AVIDUM', 'STAPHYLOCOCCUS PETTENKOFERI', 'BACILLUS HORNECKIAE', 'CORYNEBACTERIUM STATIONIS', 'MICROCOCCUS LYLAE', 'STAPHYLOCOCUS SPECIES', 'BACILLUS MEGATERIUM', 'COAGULASE NEGATIVE STAPHYLOCOCCUS 4', 'BACILLUS THURINGIENISS', 'STAPHYLOCOCCUS EPIDERMIDIS(CoNS) (1)', 'STAPHYLOCOCCUS PSEUDINTERMEDIUS', 'STAPHYLOCOCCUS AURICULARIS', 'CORYNEBACTERIUM FRENEYI', 'CORYNEBACTERIUM XEROSIS', 'STAPHYLOCOCCUS SIMULANS', 'NIALLIA (FORMERLY BACILLUS) CIRCULANS', 'CARNOBACTERIUM DIVERGENS', 'BREVIBACTERIUM CELERE', 'NOSOCOMIICOCCUS MASSILIENSIS', 'STAPHYLOCOCCUS CAPRAE', 'STAPHYLOCOCCUS EQUORUM', 'PAENIBACILLUS TYLOPILI', 'LACTOBACILLUS DELBRUECKII', 'LACTOBACILLUS REUTERI', 'BACILLUS INFANTIS', 'BREVIBACTERIUM RAVENSPURGENSE', 'CORYNEBACTERIUM ACCOLENS', 'GLEIMIA HOMINIS', 'CYTOBACILLUS OCEANISEDIMINIS', 'DOLOSIGRANULUM PIGRUM', 'CUTIBACTERIUM NAMNETENSE', 'MICROBACTERIUM OXYDANS', 'BREVIBACTERIUM LUTEOLUM', 'ROTHIA TERRAE', 'PSEUDOXANTHOMONAS SPECIES', 'ROSEOMONAS AEROFRIGIDENSIS', 'SPHINGOBACTERIUM DAEJEONENSE']

**Rare pathogens:** {'PANTOEA AGGLOMERANS', 'ANAEROCOCCUS PREVOTII', 'BACTEROIDES CACCAE (FORMERLY "3452A")', 'SPHINGOBACTERIUM MIZUTAII', 'CLOSTRIDIUM SPOROGENES', 'ACINETOBACTER PARVUS', 'BREVUNDIMONAS SP', 'ACINETOBACTER VIVIANII', 'NEISSERIA MACACAE', 'AEROMONAS VERONII', 'ACTINOTIGNUM SANGUINIS', 'SALMONELLA PARATYPHI A', 'ENTEROCOCCUS HIRAE', 'LACTOBACILLUS PARACASEI', 'CHRYSEOBACTERIUM SPECIES', 'ACTINOMYCES EUROPAEUS', 'LANCEFIELDELLA PARVULA', 'ENTEROBACTER SPECIES', 'HAEMOPHILUS PARAPHROPHILUS', 'SUTTERELLA WADSWORTHENSIS', 'RHIZOBIUM RADIOBACTER', 'ENTEROBACTER AMNIGENUS', 'AGGREGATIBACTER SEGNIS', 'CLOSTRIDIUM CLOSTRIDIFORME', 'PEDIOCOCCUS ACIDILACTICI', 'ARCANOBACTERIUM HAEMOLYTICUM', 'CLOSTRIDIUM TERTIUM', 'PSEUDOMONAS MASSILIENSIS', 'PAENIBACILLUS SPECIES', 'ACTINOMYCES SPECIES', 'FUSOBACTERIUM SPECIES', 'BIFIDOBACTERIUM BREVE', 'CLOSTRIDIUM PARAPUTRIFICUM', 'CLOSTRIDIUM INNOCUUM', 'HAEMOPHILUS SEGNIS', 'EIKENELLA CORRODENS', 'SOLOBACTERIUM MOOREI', 'EGGERTHELLA LENTA', 'VEILLONELLA ATYPICA', 'PSEUDOXANTHOMONAS KAOHSIUNGENSIS', 'MORAXELLA SPECIES', 'CAPNOCYTOPHAGA SPUTIGENA', 'ACINETOBACTER BAUMANNII', 'WINKIA NEUII', 'STREPTOCOCCUS ALACTOLYTICUS', 'BACTEROIDES NORDII', 'ANAEROCOCCUS OCTAVIUS', 'TISSIERILLA PRAEACUTA', 'AN ACID ALCOHOL FAST BACILLUS HAS BEEN ISOLATED', 'MICROBACTERIUM AURUM', 'GRANULICATELLA ELEGANS', 'STREPTOCOCCUS THERMOPHILUS', 'SALMONELLA ENTERITIDIS', 'ATOPOBIUM RIMAE', 'ACTINOMYCES ORIS', 'BURKHOLDERIA CEPACIA COMPLEX', 'LACTOBACILLUS SALIVARIUS SS SALIVARIUS', 'BACTEROIDES OVATUS', 'BIFIDOBACTERIUM SPECIES', 'ACINETOBACTER LACTUCAE', 'ACINETOBACTER NOSOCOMIALIS', 'PSEUDOGLUTAMICIBACTER CUMMINSII', 'ENTEROCOCCUS SPECIES', 'KOCURIA SPP', 'HAEMOPHILUS PARAINFLUENZAE', 'ANAEROBIC GRAM POSITIVE RODS', 'CAPNOCYTOPHAGA CANIMORSUS', 'PREVOTELLA ORALIS', 'RHODOCOCCUS SPECIES', 'VEILLONELLA DISPAR', 'ENTEROBACTER LUDWIGII', 'BIFIDOBACTERIUM DENTIUM', 'BREVIBACTERIUM SPECIES', 'RAOULTELLA TERRIGENA', 'BACTEROIDES UREOLYTICUS', 'PREVOTELLA BUCCAE', 'GRANULICATELLA ADIACENS', 'BACTEROIDES CELLULOSILYTICUS', 'RAOULTELLA ORNITHINOLYTICA', 'BREVIBACILLUS SPECIES', 'PSEUDOMONAS MENDOCINA', 'ANAEROCOCCUS NAGYAE', 'ENTEROBACTER HORMAECHEI', 'ACINETOBACTER URSINGII', 'BIFIDOBACTERIUM LONGUM', 'PREVOTELLA BERGENSIS', 'PREVOTELLA SPECIES', 'ANAEROCOCCUS VAGINALIS', 'ACTINOMYCES RADINGAE', 'PROTEUS VULGARIS', 'PSEUDOMONAS,NOT P AERUGINOSA', 'BREVUNDIMONAS VESICULARIS', 'PREVOTELLA MELANINOGENICUS', 'SERRATIA SPECIES', 'ACTINOMYCES NAESLUNDII', 'CLOSTRIDIUM CELERECRESCENS', 'MIXTA CALIDA', 'LACTOBACILLUS GASSERI', 'CLOSTRIDIUM CADAVERIS', 'KLEBSIELLA SPECIES', 'PSEUDOMONAS KOREENSIS', 'MORAXELLA CANIS', 'GORDONIA RUBRIPERTINCTA', 'AGGREGATIBACTER APHROPHILUS', 'PEPTONIPHILUS INDOLICUS', 'ALISTIPES INDISTINCTUS', 'SPHINGOBACTERIUM MULTIVORUM', 'PANTOEA SPECIES', 'CITROBACTER FREUNDII', 'ENTEROBACTER KOBEI', 'BERGEYELLA ZOOHELCUM', 'ESCHERICHIA MARMOTAE', 'CAMPYLOBACTER FETUS', 'ACTINOMYCES ODONTOLYTICUS', 'ROSEOMONAS MUCOSA', 'ANAEROBIC GRAM POSITIVE COCCI', 'ANAEROBIC GRAM NEGATIVE RODS', 'SERRATIA NEMATODIPHILA', 'FUSOBACTERIUM GONIDIAFORMANS', 'AEROMONAS SPECIES', 'STREPTOCOCCUS BOVIS', 'FACKLAMIA LANGUIDA', 'PEPTONIPHILUS SPECIES', 'OLIGELLA URETHRALIS (MORAXELLA)', 'PREVOTELLA BIVIA', 'ABIOTROPHIA DEFECTIVA', 'STREPTOCOCCUS SERO GROUP G', 'ARTHROBACTER CUMMINSII', 'SPHINGOBACTERIUM SPIRITIVORUM', 'PROTEUS HAUSERI', 'ATOPOBIUM PARVULUM', 'CLOSTRIDIUM SPECIES', 'ANAEROCOCCUS MURDOCHII', 'PSEUDOMONAS MOSSELII', 'PREVOTELLA DENTICOLA', 'CURTOBACTERIUM FLACCUMFACIENS', 'PROTEUS SPECIES', 'SERRATIA UREILYTICA', 'ACHROMOBACTER SPECIES', 'ALLOSCARDOVIA OMNICOLENS', 'LEUCONOSTOC MESENTEROIDES', 'NEISSERIA FLAVESCENS', 'KLUYVERA ASCORBATA', 'KYTOCOCCUS SCHROETERI', 'GORDONIA HONGKONGENSIS', 'AEROMONAS CAVIAE', 'ACINETOBACTER COURVALINII', 'AGGREGATIBACTER ACTINOMYCETEMCOMITANS', 'NOCARDIA CYRIACIGEORGICA', 'PARABACTEROIDES GOLDSTEINII', 'COLONIES', 'STREPTOCOCCUS SPECIES', 'PROPIONIMICROBIUM LYMPHOPHILUM', 'CLOSTRIDIUM BOLTEAE', 'SALMONELLA PARATYPHI B', 'DESULFOVIBRIO DESULFURICANS', 'HAFNIA ALVEI', 'HELCOCOCCUS SUECIENSIS', 'EGGERTHIA CATENAFORMIS', 'PSEUDOMONAS KUYKENDALLII', 'KOCURIA KRISTINAE', 'BACTEROIDES UNIFORMIS', 'CLOSTRIDIUM DIFFICILE', 'STREPTOCOCCUS VIRIDANS SPECIES', 'STREPTOCOCCUS EQUINUS', 'PREVOTELLA NIGRESCENS', 'PROVIDENCIA STUARTII', 'GARDNERELLA VAGINALIS', 'ENTEROBACTER XIANGFANGENSIS', 'PSEUDOMONAS STUTZERI', 'ACTINOBACULUM SCHAALII', 'PEPTONIPHILUS GORBACHII', 'OCHROBACTRUM ANTHROPI', 'ENTEROCOCCUS AVIUM GROUP D', 'STREPTOCOCCUS SALIVARIUS', 'ALPHA HAEMOLYTIC STREPTOCOCCI', 'LACTOCOCCUS LACTIS', 'GEMELLA HAEMOLYSANS', 'PSEUDOMONAS FULVA', 'LEPTOTRICHIA WADEI', 'MICROBACTERIUM PARAOXYDANS', 'ACINETOBACTER VARIABILIS', 'RUMINOCOCCUS GNAVUS', 'PARABACTEROIDES DISTASONIS', 'ENTEROCOCCUS RAFFINOSUS', 'DEINOCOCCUS GEOTHERMALIS', 'BILOPHILA WADSWORTHIA', 'LECLERCIA ADECARBOXYLATA', 'GEMELLA SPECIES', 'PANTOEA SEPTICA', 'LACTOBACILLUS CASEI', 'BACTEROIDES SALYERSIAE', 'STREPTOCOCCUS EQUI', 'STREPTOCOCCUS PARASANGUIS', 'CRYPTOCOCCUS NEOFORMANS', 'TRUEPERELLA BERNARDIAE', 'NEISSERIA ELONGATA', 'ACINETOBACTER RADIORESSISTENS', 'ALISTIPES ONDERDONKII', 'SCHAALIA TURICENSIS (A.TURICENSIS)', 'PSEUDOMONAS SPECIES', 'PSEUDOMONAS ORYZIHABITANS', 'ENTEROCOCCUS FAECALIS (VRE)', 'BACTEROIDES DISTASONIS', 'BACTEROIDES SPECIES', 'NEISSERIA SPECIES', 'ANAEROBIC COLONIES', 'FUSARIUM SOLANI', 'GLOBICATELLA SANGUINIS', 'ROTHIA SPECIES', 'SALMONELLA TYPHIMURIUM', 'LEUCONOSTOC SPECIES', 'MICROBACTERIUM SPP', 'RALSTONIA INSIDIOSA', 'LACTOBACILLUS SPECIES', 'GEMELLA SANGUINIS', 'LACTOCOCCUS GARVIEAE', 'ANAEROBES, SENSITIVE TO METRONIDAZOLE', 'BORDETELLA SPECIES', 'PAENIBACILLUS RESIDUI', 'DESULFOVIBRIO FAIRFIELDENSIS', 'FACKLAMIA HOMINIS', 'VEILLONELLA PARVULA', 'ROTHIA AMARAE', 'MICROBACTERIUM LACTICUM', 'CAMPYLOBACTER JEJUNI', 'CAMPYLOBACTER COLI', 'JANIBACTER INDICUS', 'ACTINOMYCES NEUII', 'GORDONIA SPUTI', 'DELFTIA ACIDOVORANS', 'EUBACTERIUM LIMOSUM', 'ACINETOBACTER JOHNSONII', 'NEISSERIA SUBFLAVA', 'STREPTOCOCCUS PERORIS', 'MIXED METRONIDAZOLE SENSITIVE COLONIES', 'SALMONELLA TYPHI', 'EIKENELLA SPECIES', 'PORPHYROMONAS GINGIVALIS (BACTEROIDES)', 'LACTOBACILLUS RHAMNOSUS ', 'STREPTOCOCCUS ADJACENS', 'LACTOBACILLUS FERMENTUM', 'PARACOCCUS SPECIES', 'ACID FAST BACILLI', 'VAGOCOCCUS PENAEI', 'CITROBACTER BRAAKII', 'BREVUNDIMONAS DIMINUTA', 'STREPTOCOCCUS MASSILIENSIS', 'PARACOCCUS YEEI', 'ROTHIA KOREENSIS', 'ACINETOBACTER SCHINDLERI', 'MIXTA INTESTINALIS', 'RAOULTELLA SPECIES', 'ANAEROCOCCUS SP', 'PSYCHROBACTER SANGUINIS', 'SACCHAROMYCES CEREVISIAE', 'STREPTOCOCCUS INFANTARIUS (Strep.bovis non biotype I)', 'CLOSTRIDIUM HATHEWAYI', 'ACINETOBACTER JUNII', 'PSEUDOMONAS PUTIDA', 'ACTINOMYCES TURICENSIS', 'SPHINGOMONAS SP', 'CHRYSEOBACTERIUM INDOLOGENES', 'SPHINGOMONAS PAUCIMOBILIS', 'DERMABACTER VAGINALIS', 'YERSINIA ENTEROCOLITICA', 'HAEMATOBACTER SPECIES', 'STREPTOCOCCUS GALLOLYTICUS', 'BREVIBACTERIUM PAUCIVORANS', 'TRICHOSPORON INKIN', 'NESTERENKONIA LACUSEKHOENSIS', 'LYSINIBACILLUS FUSIFORMIS', 'MORAXELLA CATARRHALIS', 'AEROCOCCUS SANGUINICOLA', 'ARTHROBACTER SPECIES', 'LYSINIBACILLUS SPECIES', 'PAENIBACILLUS AMYLOLYTICUS', 'CELLULOSIMICROBIUM CELLULANS'}

**Implied sensitivity**

**"AMOXICILLIN":** ["PEN/AMOXICILLIN", "PENICILLIN", "AMPICILLIN”, "PENICILLIN G", "AMP/AMOXYCILLIN"],

**"CO-AMOXICLAV":** ["PEN/AMOXICILLIN", "PENICILLIN", "AMOXICILLIN", "OXACILLIN", "AMPICILLIN", "AUGMENTIN", "PENICILLIN G", "AMP/AMOXYCILLIN", "FLUCLOXACILLIN"],

**"PENICILLIN G":** ["PEN/AMOXICILLIN", "PENICILLIN"],

**"PENICILLIN":** ["PEN/AMOXICILLIN", "PENICILLIN G"],

**"PIPTAZ":** ["PEN/AMOXICILLIN", "PENICILLIN", "OXACILLIN", "AMOXICILLIN", "AMPICILLIN", "PENICILLIN G", "CO-AMOXICLAV", "AMP/AMOXYCILLIN", "FLUCLOXACILLIN", "AUGMENTIN", "PIPERACILLIN"],

**"FLUCLOXACILLIN":** ["PENICILLIN", "PENICILLIN G", "OXACILLIN"],

**"CEFALEXIN":** ["PENICILLIN", "PEN/AMOXICILLIN", "PENICILLIN G"],

**"CEFAZOLIN":** ["PENICILLIN", "PEN/AMOXICILLIN", "PENICILLIN G", "FLUCLOXACILLIN"],

**"CEFUROXIME":** ["PENICILLIN", "PEN/AMOXICILLIN", "PENICILLIN G", "CEFALEXIN", "CEFAZOLIN"],

**"CEFIXIME":** ["PENICILLIN", "PEN/AMOXICILLIN", "PENICILLIN G", "CEFALEXIN", "CEFAZOLIN", "CEFUROXIME"],

**"CEFOTAXIME":** ["PEN/AMOXICILLIN", "PENICILLIN", "OXACILLIN", "AMOXICILLIN", "PENICILLIN G", "AMPICILLIN", "AMP/AMOXYCILLIN", "CEFOXITIN", "FLUCLOXACILLIN"],

**"CEFTAZIDIME":** ["PENICILLIN", "PEN/AMOXICILLIN", "PENICILLIN G", "CEFALEXIN", "CEFAZOLIN", "CEFUROXIME"],

**"CEFTRIAXONE":** ["PEN/AMOXICILLIN", "PENICILLIN", "OXACILLIN", "AMOXICILLIN", "PENICILLIN G", "AMPICILLIN", "AMP/AMOXYCILLIN", "CEFOXITIN", "FLUCLOXACILLIN", "CEFRADINE", "CO-AMOXICLAV"],

**"CEFTAZ/AVIBACTAM":** ["CEFTAZ/AVIBACTA", "PENICILLIN", "PEN/AMOXICILLIN", "PENICILLIN G", "CEFALEXIN", "CEFAZOLIN", "CEFUROXIME", "CEFTAZIDIME"],

**"CLARITHROMYCIN":** ["ERYTHROMYCIN"],

**"AZITHROMYCIN":** ["ERYTHROMYCIN"],

**"COTRIMOXAZOLE":** ["CO-TRIMOXAZOLE", "TRIMETHOPRIM", "TRIMETH-SULFAMETHOXA"],

**"DALBAVANCIN":** ["VANCOMYCIN", "TEICOPLANIN"],

**"DOXYCYCLINE":** ["TETRACYCLINE"],

**"DAPTOMYCIN":** ["DAPTOMYCIN E TEST"],

**"ERTAPENEM":** ["FLUCLOXACILLIN", "AUGMENTIN", "AMOXICILLIN", "PIPTAZ", "PENICILLIN", "PENICILLIN G"],

**"MEROPENEM":** ["ERTAPENEM", "AMPICILLIN", "OXACILLIN", "PENICILLIN", "CEFTRIAXONE", "CO-AMOXICLAV", "FLUCLOXACILLIN", "PEN/AMOXICILLIN", "PENICILLIN G", "AUGMENTIN", "AMOXICILLIN"],

**"TEICOPLANIN":** ["VANCOMYCIN"],

**"TEMOCILLIN":** ["PENICILLIN", "AMOXICILLIN"]}

**Implied resistance**

**"AMOXICILLIN":** ["PEN/AMOXICILLIN", "CO-AMOXICLAV", "AMPICILLIN", "AUGMENTIN", "AMP/AMOXICILLIN", "PIPTAZ", "CEFTAZIDIME", "CEFTRIAXONE"],

**"PENICILLIN G":** ["PEN/AMOXICILLIN", "PENICILLIN", "CO-AMOXICLAV", "MEROPENEM"],

**"PENICILLIN":** ["PEN/AMOXICILLIN", "PIPTAZ", "CO-AMOXICLAV", "CEFTRIAXONE", "CEFTAZIDIME", "TEMOCILLIN"],

**"FLUCLOXACILLIN":** ["CO-AMOXICLAV", "ERTAPENEM", "MEROPENEM", "PIPTAZ"],

**"CO-AMOXICLAV":** ["AUGMENTIN", "PIPTAZ", "MEROPENEM"],

**"CEFTRIAXONE":** ["MEROPENEM"],

**"AZITHROMYCIN":** ["ERYTHROMYCIN", "CLARITHROMYCIN"],

**"CLARITHROMYCIN":** ["ERYTHROMYCIN"],

**"COTRIMOXAZOLE":** ["TRIMETH-SULFAMETHOXAZOLE", "TRIMETH-SULFAMETHOXA"],

**"DOXYCYCLINE":** ["TETRACYCLINE"],}

### Supplementary Bibliography

1	Hsu Y-C, Hong M-Y, Tsai C-H, Su B-A, Lee C-C. Associations between delays in appropriate antimicrobial therapy or adequate source control and mortality adults with community-onset bacteremia: etiologic anaerobes vs. aerobes. *Journal of Infection and Chemotherapy* 2026; **32**: 103031.

2	Huang P-H, Lee C-H, Chi C-H, Hong M-Y, Lee C-C. Dissimilar impacts of inappropriate administration of empirical antimicrobials on mortality between cirrhotic and non-cirrhotic adults with bloodstream infections. *Journal of Infection and Chemotherapy* 2026; **32**: 102973.

3	Capsoni N, Azin GM, Scarnera M, *et al.* Bloodstream infections due to multi-drug resistant bacteria in the emergency department: prevalence, risk factors and outcomes—a retrospective observational study. *Intern Emerg Med* 2025; **20**: 573–83.

4	Hung Y-P, Chen P-L, Ho C-Y, *et al.* Prognostic Effects of Inappropriate Empirical Antimicrobial Therapy in Adults With Community-Onset Bacteremia: Age Matters. *Front Med* 2022; **9**: 861032.

5	Aryee A, Rockenschaub P, Gill MJ, Hayward A, Shallcross L. The relationship between clinical outcomes and empirical antibiotic therapy in patients with community-onset Gram-negative bloodstream infections: a cohort study from a large teaching hospital. *Epidemiol Infect* 2020; **148**: e225.

6	Lee C-H, Yang C-Y, Hsieh C-C, Hong M-Y, Lee C-C. Differential impacts of inappropriate empirical therapy on ED patients with Staphylococcus aureus and streptococci bacteremia. *The American Journal of Emergency Medicine* 2020; **38**: 940–6.

7	Lee C-C, Lee C-H, Hong M-Y, Hsieh C-C, Tang H-J, Ko W-C. Propensity-matched analysis of the impact of extended-spectrum β-lactamase production on adults with community-onset Escherichia coli, Klebsiella species, and Proteus mirabilis bacteremia. *Journal of Microbiology, Immunology and Infection* 2018; **51**: 519–26.

8	Lee C-C, Lee C-H, Hong M-Y, Tang H-J, Ko W-C. Timing of appropriate empirical antimicrobial administration and outcome of adults with community-onset bacteremia. *Crit Care* 2017; **21**: 119.

9	Kim T, Yoo J, Lee S, Jung W. Clinical Characteristics, Empirical Antibiotic Appropriateness, and Outcomes of Gram-Positive Versus Gram-Negative Bacteremia in Emergency Department Patients with Sepsis. *Medicina* 2026; **62**: 1353.

10	Awadh A, Sheerah A, Alsaeed M, *et al.* Twenty-two years of Aeromonas septicemia: Clinical characteristics, antimicrobial resistance patterns, and mortality predictors in a tertiary care center. *New Microbes and New Infections* 2026; **72**: 101774.

11	Vera Y, Zamudio NI, Rojas BE, *et al.* 28-day all-cause mortality and associated factors in cancer patients with bacteremia at a peruvian referral center. *PLoS One* 2026; **21**: e0349381.

12	Walker MK, Yek C, Sarzynski S, *et al.* Survival trends in patients with difficult-to-treat, antibiotic-resistant, Gram-negative infections in the era of next-generation antibiotics in the USA: a retrospective cohort study. *The Lancet Infectious Diseases* 2026; **26**: 659–70.

13	Atamna A, Babich T, Nahhas A, *et al.* The Impact of Early Empirical Antibiotic Therapy on the Mortality of Bacteremia Patients with Klebsiella Infection: A Retrospective Cohort Study. *JCM* 2026; **15**: 337.

14	Foo MZQ, Yong Y, Lai DCM, *et al.* Comparative analysis of 30-day and 1-year mortality in carbapenem-resistant versus non-carbapenem-resistant Enterobacterales bacteremia. *American Journal of Infection Control* 2026; **54**: 421–8.

15	Atamna A, Mahajneh B, Wazana Y, Dahamsheh S, Ben-Zvi H, Bishara J. Outcomes of Hospitalized Octogenarians with E. coli Bacteremia—Retrospective Cohort Study. *Pathogens* 2025; **14**: 1154.

16	Alwashaish MM. Clinical outcomes and risk factors associated with bloodstream infections caused by multidrug-resistant Gram-negative bacteria in hospitalized patients: a prospective cohort study in Libya. *Journal of Medical Microbiology* 2025; **74**. DOI:10.1099/jmm.0.002101.

17	Atamna A, Wazana Y, Ben-Zvi H, Shochat T, Bishara J, Nutman A. Does Early Concordant Antibiotic Treatment Reduce Mortality Among Hospitalized Patients with Carbapenem-Resistant Acinetobacter baumannii Bacteremia? A Retrospective Cohort Study. *JCM* 2025; **14**: 6485.

18	Rinaldi M, Rancan I, Malerba F, *et al.* *Enterococcus faecium* bacteraemia: a multicentre observational study focused on risk factors for clinical and microbiological outcomes. *Journal of Antimicrobial Chemotherapy* 2025; **80**: 2247–56.

19	Bussini L, Bavaro DF, Brunetta E, *et al.* What Is the Impact of Anti-Enterococcal Empirical Therapy on Survival of Patients With Enterococcal Bloodstream Infections? *Clinical Infectious Diseases* 2026; **82**: 228–37.

20	Allel K, Peters A, Furuya-Kanamori L, *et al.* Impact of inappropriate empirical antibiotic therapy on in-hospital mortality: a retrospective multicentre cohort study of patients with bloodstream infections in Chile, 2018–2022. *bmjph* 2024; **2**: e001289.

21	Flórez Riaño AF, Rojas Castro OJ, Ospina S, Ramírez-Sánchez IC. Association between inappropriate empirical antimicrobial therapy and mortality in gram-negative bloodstream infections in patients with febrile neutropenia and hematological malignancy. *Journal of Infection and Chemotherapy* 2025; **31**: 102538.

22	Cheng Y, Cheng Q, Zhang R, *et al.* Retrospective analysis of molecular characteristics, risk factors, and outcomes in carbapenem-resistant Klebsiella pneumoniae bloodstream infections. *BMC Microbiol* 2024; **24**: 309.

23	Park K-H, Jung YJ, Lee HJ, *et al.* Impact of multidrug resistance on outcomes in hematologic cancer patients with bacterial bloodstream infections. *Sci Rep* 2024; **14**: 15622.

24	Wang J, Mu M, Zhu J, *et al.* Adult acute leukemia patients with gram-negative bacteria bloodstream infection: Risk factors and outcomes of antibiotic-resistant bacteria. *Ann Hematol* 2024; **103**: 4021–31.

25	Ma Z, Lai C, Zhang J, *et al.* High mortality associated with inappropriate initial antibiotic therapy in hematological malignancies with Klebsiella pneumoniae bloodstream infections. *Sci Rep* 2024; **14**: 13041.

26	Xu S, Song Z, Han F, Zhang C. Effect of appropriate empirical antimicrobial therapy on mortality of patients with Gram-negative bloodstream infections: a retrospective cohort study. *BMC Infect Dis* 2023; **23**: 344.

27	Herrera S, Morata L, Sempere A, *et al.* Pseudomonas aeruginosa Bloodstream Infection, Resistance, and Mortality: Do Solid Organ Transplant Recipients Do Better or Worse? *Antibiotics* 2023; **12**: 380.

28	García-Rodríguez JF, Mariño-Callejo A. The factors associated with the trend in incidence of Bacteraemia and associated mortality over 30 years. *BMC Infect Dis* 2023; **23**: 69.

29	Ohnuma T, Chihara S, Costin B, *et al.* Association of Appropriate Empirical Antimicrobial Therapy With In-Hospital Mortality in Patients With Bloodstream Infections in the US. *JAMA Netw Open* 2023; **6**: e2249353.

30	Ababneh MA, Al Domi M, Rababa’h AM. Antimicrobial use and mortality among intensive care unit patients with bloodstream infections: implications for stewardship programs. *Heliyon* 2022; **8**: e10076.

31	Yoon CH, Bartlett S, Stoesser N, *et al.* Mortality risks associated with empirical antibiotic activity in *Escherichia coli* bacteraemia: an analysis of electronic health records. *Journal of Antimicrobial Chemotherapy* 2022; **77**: 2536–45.

32	Ayaz CM, Hazirolan G, Sancak B, Hascelik G, Akova M. Factors Associated with Gram-Negative Bacteremia and Mortality in Neutropenic Patients with Hematologic Malignancies in a High-Resistance Setting. *Infect Dis Clin Microbiol* 2022; **4**: 87–98.

33	Albasanz-Puig A, Durà-Miralles X, Laporte-Amargós J, *et al.* Effect of Combination Antibiotic Empirical Therapy on Mortality in Neutropenic Cancer Patients with Pseudomonas aeruginosa Pneumonia. *Microorganisms* 2022; **10**: 733.

34	Man M, Shum H, Li K, Yan W. Impact of appropriate empirical antibiotics on clinical outcomes in Klebsiella pneumoniae bacteraemia. *Hong Kong Med J* 2021; published online Aug 13. DOI:10.12809/hkmj208698.

35	Chen L, Han X, Li Y, Li M. Assessment of Mortality-Related Risk Factors and Effective Antimicrobial Regimens for Treatment of Bloodstream Infections Caused by Carbapenem-Resistant *Enterobacterales*. *Antimicrob Agents Chemother* 2021; **65**: e00698-21.

36	Baltas I, Stockdale T, Tausan M, *et al.* Impact of antibiotic timing on mortality from Gram-negative bacteraemia in an English district general hospital: the importance of getting it right every time. *Journal of Antimicrobial Chemotherapy* 2021; **76**: 813–9.

37	Kadri SS, Lai YL, Warner S, *et al.* Inappropriate empirical antibiotic therapy for bloodstream infections based on discordant in-vitro susceptibilities: a retrospective cohort analysis of prevalence, predictors, and mortality risk in US hospitals. *The Lancet Infectious Diseases* 2021; **21**: 241–51.

38	Chen F-C, Ho Y-N, Cheng H-H, Wu C-H, Change M-W, Su C-M. Does inappropriate initial antibiotic therapy affect in-hospital mortality of patients in the emergency department with *Escherichia coli* and *Klebsiella pneumoniae* bloodstream infections? *Int J Immunopathol Pharmacol* 2020; **34**: 2058738420942375.

39	Lambregts MMC, Wijnakker R, Bernards AT, Visser LG, Le Cessie S, De Boer MGJ. Mortality After Delay of Adequate Empiric Antimicrobial Treatment of Bloodstream Infection. *JCM* 2020; **9**: 1378.

40	Papadimitriou-Olivgeris M, Kolonitsiou F, Karamouzos V, *et al.* Molecular characteristics and predictors of mortality among Gram-positive bacteria isolated from bloodstream infections in critically ill patients during a 5-year period (2012–2016). *Eur J Clin Microbiol Infect Dis* 2020; **39**: 863–9.

41	Katsarou I, Paraskevopoulou N-M, Papadimitriou-Olivgeris M, *et al.* Fatality of Staphylococcus aureus infections in a Greek university hospital: role of inappropriate empiric treatment, methicillin resistance, and toxin genes’ presence. *Eur J Clin Microbiol Infect Dis* 2020; **39**: 443–50.

42	Tang Y, Wu X, Cheng Q, Li X. Inappropriate initial antimicrobial therapy for hematological malignancies patients with Gram-negative bloodstream infections. *Infection* 2020; **48**: 109–16.

43	Martinez-Nadal G, Puerta-Alcalde P, Gudiol C, *et al.* Inappropriate Empirical Antibiotic Treatment in High-risk Neutropenic Patients With Bacteremia in the Era of Multidrug Resistance. *Clinical Infectious Diseases* 2020; **70**: 1068–74.

44	Schuttevaer R, Alsma J, Brink A, *et al.* Appropriate empirical antibiotic therapy and mortality: Conflicting data explained by residual confounding. *PLoS ONE* 2019; **14**: e0225478.

45	Patolia S, Abate G, Patel N, Patolia S, Frey S. Risk factors and outcomes for multidrug-resistant Gram-negative bacilli bacteremia. *Therapeutic Advances in Infection* 2018; **5**: 11–8.

46	Yamaga S, Shime N. Association between appropriate empiric antimicrobial therapy and mortality from bloodstream infections in the intensive care unit. *Journal of Infection and Chemotherapy* 2018; **24**: 267–71.

47	Park SY, Lee EJ, Kim T, *et al.* Early administration of appropriate antimicrobial agents to improve the outcome of carbapenem-resistant Acinetobacter baumannii complex bacteraemic pneumonia. *International Journal of Antimicrobial Agents* 2018; **51**: 407–12.

48	Xie Y, Tu B, Xu Z, *et al.* Bacterial distributions and prognosis of bloodstream infections in patients with liver cirrhosis. *Sci Rep* 2017; **7**: 11482.

49	Man MY, Shum HP, Chan YH, *et al.* Clinical predictors and outcomes of Klebsiella pneumoniae bacteraemia in a regional hospital in Hong Kong. *Journal of Hospital Infection* 2017; **97**: 35–41.

50	for the Danish Collaborative Bacteraemia Network (DACOBAN), Gradel KO, Jensen US, *et al.* Impact of appropriate empirical antibiotic treatment on recurrence and mortality in patients with bacteraemia: a population-based cohort study. *BMC Infect Dis* 2017; **17**: 122.

51	Savage RD, Fowler RA, Rishu AH, *et al.* The Effect of Inadequate Initial Empiric Antimicrobial Treatment on Mortality in Critically Ill Patients with Bloodstream Infections: A Multi-Centre Retrospective Cohort Study. *PLoS ONE* 2016; **11**: e0154944.

52	Fitzpatrick JM, Biswas JS, Edgeworth JD, *et al.* Gram-negative bacteraemia; a multi-centre prospective evaluation of empiric antibiotic therapy and outcome in English acute hospitals. *Clinical Microbiology and Infection* 2016; **22**: 244–51.

53	Migiyama Y, Yanagihara K, Kaku N, *et al.* *Pseudomonas aeruginosa* Bacteremia among Immunocompetent and Immunocompromised Patients: Relation to Initial Antibiotic Therapy and Survival. *Jpn J Infect Dis* 2016; **69**: 91–6.

54	NHS England. ADMISSION METHOD. NHS Data model and dictionary. https://www.datadictionary.nhs.uk/attributes/admission_method.html (accessed Dec 21, 2026).

55	National institute for health and care excellence. Overview | Suspected sepsis in people aged 16 or over: recognition, assessment and early management | Guidance | NICE. 2025; published online Nov 19. https://www.nice.org.uk/guidance/ng253 (accessed Dec 21, 2026).

56	Gilbert DN. The sanford guide to antimicrobial therapy. 2023.

57	Royston P, Parmar MKB. Flexible parametric proportional‐hazards and proportional‐odds models for censored survival data, with application to prognostic modelling and estimation of treatment effects. *Statistics in Medicine* 2002; **21**: 2175–97.

58	Liu X, Pawitan Y, Clements MS. Generalized survival models for correlated time‐to‐event data. *Statistics in Medicine* 2017; **36**: 4743–62.

59	Biases in electronic health record data due to processes within the healthcare system: retrospective observational study. *BMJ* 2018; : k4416.

60	Pritchard E, Fawcett N, Quan TP, Crook D, Peto TEa, Walker AS. Combining Charlson and Elixhauser scores with varying lookback predicated mortality better than using individual scores. *Journal of Clinical Epidemiology* 2021; **130**: 32–41.
